# A retrospective bioinformatics analysis of SARS-CoV-2 wastewater amplicons using long-read sequencing data for evaluating potential variant surveillance in Rajasthan, India

**DOI:** 10.64898/2026.12.04.26369635

**Authors:** Aditi Nag, Dhvnit Mehta, Akhilendra Bhushan Gupta, Sudipti Arora, Prashanth Suravajhala

## Abstract

Waste-water based epidemiology (WBE) using Oxford Nanopore Technologies (ONT) sequencing has enabled high-resolution pathogen surveillance, detecting novel mutations and community-level prevalence. This study evaluates the utility of ONT-based (Midnight) amplicon sequencing for real-time wastewater surveillance of SARS-CoV-2 in Rajasthan, India, over a seven-month period (December 2022–June 2023). A total of 28 untreated sewage samples were processed using an optimized ARTIC-style workflow to generate viral genomes at variable depths (1–69x). Lineage assignment via Nextclade revealed a clear temporal succession of Omicron subvariants: early dominance of BA.1.1 and BA.2 lineages shifted toward emerging recombinant and XBB subvariants (notably XBB.1.5 and XBB.1.16), mirroring clinical surveillance reports from INSACOG and WHO. Freyja deconvolution of May-June samples yielded lineage-group abundance estimates, showing both correspondence and discrepancies with consensus-based assignments. Coverage and workflow success rates strongly influenced lineage assignments and relative lineage abundance estimation, underscoring the need for sufficient sequencing depth and genome breadth for confident variant placement. Despite limitations regarding batch size requirements, low-frequency variant detection, and potential sequencing dropouts, this methodology reflected major variant transitions broadly concordant with clinical and national surveillance data. These findings highlight the potential of ONT-based wastewater sequencing as a complementary, rapid and community-level genomic surveillance approach while emphasizing the importance of improved genomic recovery for mixed wastewater-derived viral signals.

## 1. Introduction

Severe Acute Respiratory Syndrome Coronavirus 2 (SARS-CoV-2), the etiological agent of coronavirus disease 2019 COVID-19, emerged in late 2019 and rapidly escalated into a global pandemic characterized by high transmissibility and substantial morbidity [1]. Public health responses including mass testing, social distancing and vaccination campaigns, have relied heavily on clinical surveillance via nasopharyngeal/oropharyngeal swabs with Reverse Transcription Quantitative Polymerase Chain Reaction (RT-qPCR) providing individual-level data demanding extensive logistics [2, 3]. Environmental surveillance, particularly wastewater-based epidemiology (WBE), offers a noninvasive, cost-effective complement to clinical testing. By sampling community sewage, WBE detects SARS-CoV-2 genomic Ribonucleic Acid (RNA) shed by symptomatic, asymptomatic and presymptomatic carriers, often days to weeks before clinical case surges [4, 5]. This makes wastewater a leading indicator of community transmission and an invaluable tool for early warning.

Sequencing of wastewater-derived viral RNA has the potential to extend WBE beyond mere detection into the realm of variant tracking. However, a few analytical challenges arise, e.g. a) low viral titers and RNA degradation can compromise genome coverage; b) mixed infections and background microbial RNA may complicate variant calling; and c) Polymerase Chain Reaction (PCR) amplification bias may skew representation of certain regions [6]. In this work, we retrospectively analyzed SARS-CoV-2 amplicon sequencing data from wastewater collected at 18 sampling sites across Jaipur city, including sewage treatment plants (STPs). The samples were sequenced in seven batches between December 2022 and June 2023, a time period during most of which COVID-19 was considered a worldwide emergency, with downstream bioinformatics analyses performed (Supplementary Figure S1 and Table S2/Supplementary File S1). Building on established protocols and pipelines, we evaluated the feasibility and performance of Oxford Nanopore Technologies (ONT)-based wastewater sequencing employing the Midnight Protocol [7] for SARS-CoV-2 variant detection and surveillance in Rajasthan, India. Specifically, we aimed to a) assess read quality, sequencing depth and genome coverage breadth to evaluate the suitability for reliable consensus generation; b) detect and characterize mutations e.g. Single Nucleotide Polymorphisms (SNPs), Multinucleotide Polymorphisms (MNPs), Insertions and Deletions (indels) and compare substitution patterns to known evolutionary signatures; c) predict phylogenetic distribution and assign clades and Pango lineage labels [8], further evaluating concordance from the samples sequenced; d) construct annotated phylogenies to visualize sample placement and finally e) evaluate surveillance utility by comparing WBE variant timelines to public clinical data for surveillance potential; utilizing data from Global Initiative on Sharing All Influenza Data (GISAID) [9].

## 2. Methodology

### 2.1 Wastewater Collection, Processing, Viral RNA Extraction

The sampling sites comprised municipal sewage treatment plants (STPs; 61.1%, n = 11), institutional STPs (22.2%, n = 4), healthcare facilities with in-patient infrastructure (11.1%, n = 2), and a surface water body (Jal Mahal Lake; 5.6%, n = 1). To achieve representative coverage, the study region was partitioned into three geographic zones. Each zone was sampled twice weekly between 08:00 and 11:00 hrs IST. 1 litre grab samples of raw influent were collected in sterile, high-density polyethylene (HDPE) containers. Field metrics, including sample temperature and collection times, were logged at each site. Samples were transported to the laboratory maintaining a strict cold chain and were pasteurized immediately upon receipt to ensure biosafety. Duplicate 45 mL aliquots of pasteurized wastewater were centrifuged at 5,000 × g (5,000 rpm) for 10 min at 4 °C to pellet particulate matter. Without disturbing this pellet 40 mL portion of the clarified supernatant was harvested and sequentially filtered under vacuum through stacked Whatman Grade 1 filter papers followed by a 0.22 µm polyethersulfone (PES) membrane filter (HiMedia, India), oriented shiny side down to prevent clogging. Viral particles were then concentrated via polyethylene glycol (PEG) precipitation: the 40 mL filtrate was combined with PEG 8000 (8% w/v) and NaCl (0.8g per 40 ml) in a sterile 50 mL tube and incubated at 4–8 °C with gentle agitation (150–160 rpm) for 2 to 4 h (or overnight) until fully dissolved. Precipitated viral complexes were pelleted by centrifugation at 15,000 × g (10,000 rpm; Eppendorf 5910R) for 30 min at 4 °C. Supernatants were immediately decanted, and pellets were resuspended in 140 µL of elution buffer for 5 min. One duplicate resuspended pellet was archived at −80 °C, while the second was processed immediately for nucleic acid extraction. Along with this resuspended supernatant fraction pellets and pre processed wastewater samples by “Direct method”, as previously described in Nag et al., 2025 [10], were also sent for RNA extraction. While the viral RNA from Direct method was isolated using automated extraction [10] the two other types of pre-processed samples were extracted manually using the QIAamp Viral RNA Mini Kit (QIAGEN, Germany) following the manufacturer’s instructions on “Spin protocol” as given in the QIAamp® Viral RNA Mini Handbook, June 2023 issue [11].

All extracted RNA samples were screened for SARS-CoV-2 targeting specific viral genes using two independent commercial RT-qPCR test kits. RT-qPCR was performed using the GenePath Dx CoViDx One v2.1.1TK Quantitative Kit (GenePath Diagnostics / Achiralabs Pvt. Ltd., Bengaluru, India) as per the manufacturer’s instructions. Qualitative RT-PCR was done as per the protocols described in Nag et al., 2025. All bio-hazardous procedures were executed strictly within a Biosafety Level 2 (BSL-2) facility adhering to institutional safety protocols, including 1% freshly prepared sodium hypochlorite decontamination and standard autoclaving of waste. Longitudinally, the top 112 SARS-CoV-2 positive wastewater samples demonstrating the highest viral load, evaluated by combining and comparing cycle threshold (Ct) values across both RT-qPCR kits, were selected and sent for ONT Midnight amplicon sequencing.

The sequencing was performed by National Institute of Immunology (NII), Delhi, India using the Midnight Primer scheme and sequencing data was further analyzed resulting in 112 FASTQ files, across the following seven batches: Early December 2022 (8 samples), Late December 2022 (35 samples), Early February 2023 (12 samples), Late February 2023 (19 samples), March 2023 (6 samples), May 2023 (23 samples) and June 2023 (9 samples). They were analysed retrospectively, as described below. The ARTIC primer scheme adapted for ONT and its Midnight protocol (tiled ∼1.2 kb amplicons) enable rapid library preparation and real-time sequencing optimized for low-concentration, degraded samples typical of sewage. We employed a workflow with various tools that included read preprocessing and quality check using fastcat, bamstats [12], reference alignment with primer trimming, Minimap2 [13], consensus polishing and variant calling using Medaka [14], and clade assignment via Nextclade [15] and Pango lineage assignment using Pangolin [16] lead to ‘Unassigned’ flags, leading to use of Nextclade web (https://clades.nextstrain.org via Nextstrain, last accessed on September 28, 2025) [17]. Phylogenetic placement was evaluated through manual inspection and curation of the provisional sample placements on the global reference tree of Nextclade. Whereas metadata sequencing dates, flow-cell type and run IDs were extracted from FASTQ headers for downstream validation, deconvolution based tools and pipelines such as Freyja, Aquascope [18, 19] were not employed initially and later Freyja was used to assess for deconvolution among the samples.

### 2.2 Downstream analyses

Sequencing reads from 112 samples were inspected for integrity using Falco [20] on the useGalaxy.eu platform (last accessed November 16, 2026) [21], evaluating per-base quality, read-length distribution, and duplication levels. Alignment to the reference sequence and primer-trimming were executed using the wf-artic Nextflow pipeline [22, 23; Figure 1] via the ONT EPI2ME desktop application. This GUI-driven workflow streamlined the SARS-CoV-2 amplicon assembly process through the following steps:

**Figure 1.**
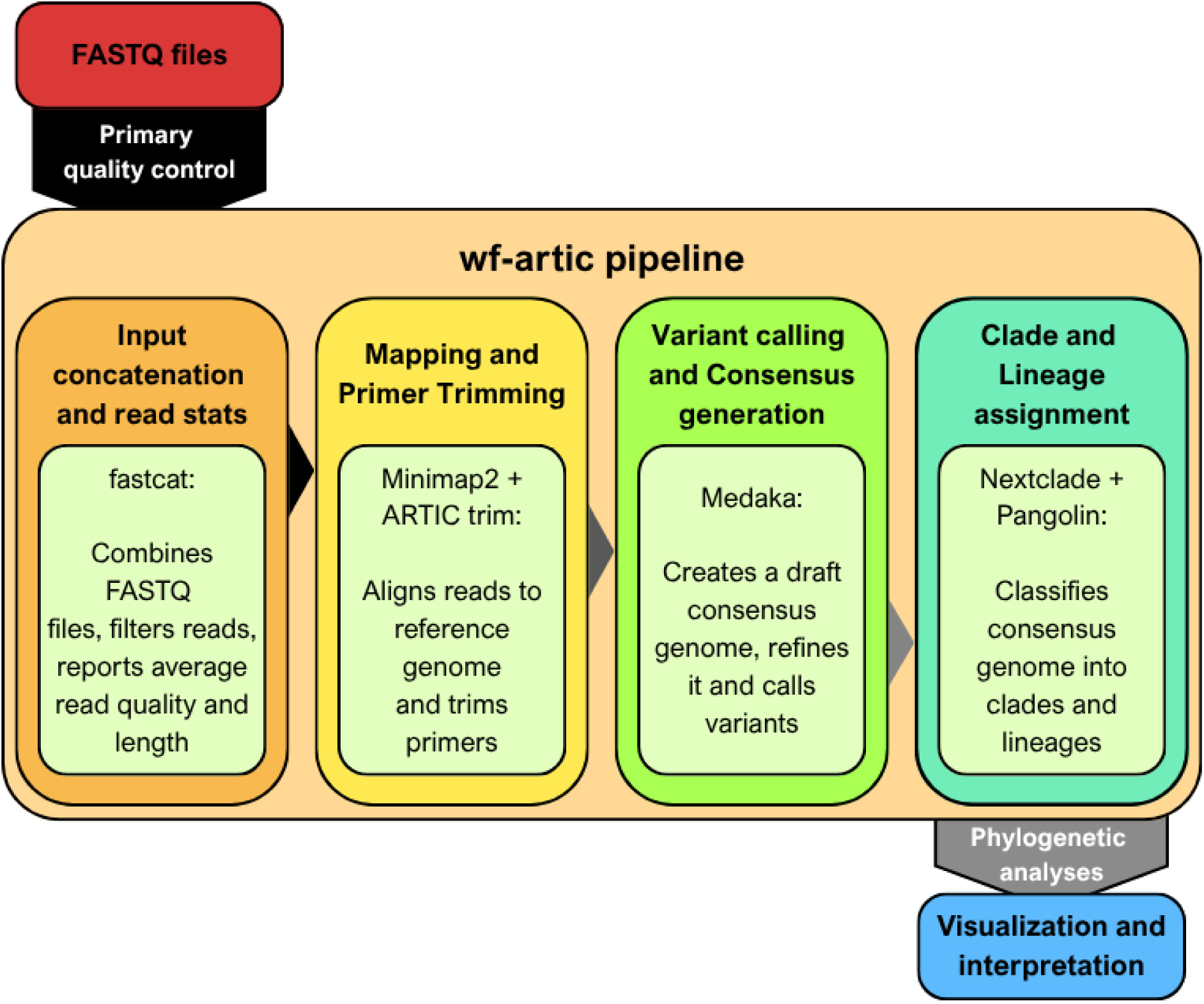
Overview of the <u>wf-artic pipeline</u> and workflow.

1. Read Preprocessing and Filtering (fastcat and bamstats): Concatenation, read statistics generation, and length filtering.

2. Alignment (Minimap2): Read mapping against the Wuhan-Hu-1 reference sequence.

3. Primer-Trimming (ARTIC): Alignment-based primer clipping using the Midnight-ONT V3 scheme [24].

4. Consensus Generation and Variant Calling (Medaka): Polishing and variant calling.

5. Lineage Assignment: Clade and Pango lineage assignment via Nextclade and Pangolin, respectively.

The following were the key parameter configurations:

● Basecaller Model Override: Set to dna_r9.4.1_e8_fast@v3.4 following pilot testing, as the internal FASTQ tag was unreadable by wf-artic processes (note: this setting overrides the tag without performing re-basecalling).
● Filtering and Quality Thresholds: Read length was set to 150–3000 bp, normalization to 200x, and soft-clip limits to 50 bp, per the tool documentation.
● Report Depth: Set to 10x for non-June batches and 20x for June batches (used exclusively for reporting reads above the threshold, without masking).

Full details on parameter values and tool versions are available in Supplementary File S1

### 2.3 Data Processing and Sample Filtering

Following the initial run, the wf-artic pipeline was re-run on all monthly-segregated FASTQ batches. Samples were excluded if they had zero reported genome breadth at ≥10× or a workflow-integrated Nextclade consensus-alignment error (see Table S1, Supplementary File S1). This process retained 28 out of 112 samples across 6 batches; none of the six samples from March 2023 were retained. When the workflow-integrated Pangolin (v4.3.1; pangolin-data v1.33) yielded ’Unassigned’ Pango lineage labels after these re-runs, the resulting consensus FASTA sequences, alongside the Wuhan-Hu-1 reference sequence, were submitted to the Nextclade web application (v3.14.1, dataset nextstrain/sars-cov-2/wuhan-hu-1/orfs). This was used for clade and Pango lineage assignment, Nextclade-based quality control (QC) metrics, and placement onto the global reference tree. Each sample was represented by one consensus sequence, providing a provisional lineage assignment rather than an estimate of the lineage mixture within that sample. The resulting samples placed on the global reference tree in Newick format were exported and visualized using iTOL [25] alongside Nextclade clade and Pango lineage labels. The tree data and assigned phylogenies are available in Nextclade JSON format (Supplementary Data S4). The global tree was pruned to retain only the branches with the 28 sample tips, with Nextclade clade and Pango lineage labels assigned to the tips using the Nextclade web report (phylogenetic tree supplied as a Newick file in Supplementary Data S5). Detailed tables and report excerpts (Supplementary Tables S2–S6) are available in Supplementary File S1 and Data S4. Sample-level alignment coverage and QC metrics were compiled in Supplementary Table S6. These binary alignment map (BAM)-derived metrics were calculated from sorted, primer-trimmed alignments and include: Primary mapped read counts, mean and median depth across the reference genome (including zero-depth positions), genome breadth at ≥1x, ≥10x, and ≥20x, % Ns, retention status for filtered and phylogenetic analysis, Nextclade web QC status and provisional lineage assignments

To further assess the lineage compositions of these samples, an additional read-level lineage deconvolution analysis was performed on the May and June 2023 samples using Freyja through the Galaxy platform (last accessed November 2026, https://usegalaxy.eu). Primer-trimmed, aligned BAM files from wf-artic results were used to generate variant calls and sequencing-depths using Freyja Call Variants (v2.0.7+galaxy0). Relative lineage abundances were subsequently estimated using Freyja Demix (v2.0.7+galaxy0) with default parameters. Genome coverage breadth was reported at a depth threshold of ≥10x for both batches. Bootstrap-derived percentile intervals were obtained for the successful Demix analyses. Sample-level abundance estimates, genome breadth, model-fitting residuals and bootstrap outcomes are presented in Supplementary Table S7.

### 2.4 Qualitative comparison with clinical data from the same region

The lineage assignments to the wastewater derived sequences were then compared with SARS-CoV-2 clinical sequence metadata retrieved from the GISAID EpiCov database. This involved searching the database for records with a collection data between 1st October 2022 and 31st August 2023 (2 months extension before and after the wastewater collection period ranging from December 2022 to June 2023, to account for lineage trends), resulting a total of 811 sequences that had their collection dates ranging from December 23, 2022 to May 16, 2023 in the region of Jaipur, Rajasthan, India (doi.org/10.55876/gis8.261103vs last accessed on November 17, 2026). This dataset included Pango lineage assignments (one assignment per record, except for one April 2023 record with a consensus call), with a total 52 distinct lineages across the dataset which were further used to summarize lineage distributions for qualitative assessment of temporal concordance. The distinct lineages (tabulated in Table 5) from the clinical records were grouped together (groupings in the table below) based on their Pango nomenclature and aliases of the lineages.

These groupings along with the exact lineage trends were used for assessing temporal concordance. The large difference between the clinical records (n=811) and the wastewater samples (n=28), along with their low genome coverage and distinct sampling methods between the two datasets limited this concordance analysis beyond a descriptive and contextual comparison.

## 3. Results

### 3.1 Variation in the sample coverage depth, breadth and variant counts was observed

Wastewater samples have a variable matrix with diluted genomic presence, leading to a low quality yield of nucleic acids. Previously it has been shown that this low quality signal is sufficient to indicate the variants of concern by employing short read sequencing [18]. Since long read sequence technology has its own advantages, an assessment of read quality, sequencing depth and genome coverage breadth from these samples was done to evaluate the suitability for reliable consensus generation. The 28 sample-level depth values were obtained from wf-artic workflow results, ranging from 1x to 69x with a sample-weighted mean of 20.18x and a median of 8.5x across the sample mean depths(Supplementary Table S3,). Batch mean values ranged from 2.0x in Late February to 43.2x in June 2023. The reported mean coverage breadth which was equal or above the batch-specific depth threshold ranged from 3.3% to 22.2%. Additionally, a sample-level alignment coverage across the batches derived from BAM-metrics, which included 108 of the 112 samples (4 samples from early December 2022 had unretrievable BAM records; Supplementary Table S6). The data was then analyzed for any detectable mutations, as described above. The whole-reference median depth of each sample was zero, reflecting coverage of fewer than half of the reference positions. We tabulated batchwise genome coverage averages (Table 2) and variant calls (Table 3).

**Table 1.** Clinical dataset lineage groupings based on Pango nomenclature.

| **Lineage group** | **Included clinical lineages** | **Grouping logic** |
|---|---|---|
| BA.2.75-related | BA.2.75.*, BM.*, BN.*, BR.*, CA.* | BA.2.75 descendants, including aliased lineages |
| BA.5-related | BA.5.1.18, BA.5.2 | BA.5 ancestry |
| BA.2.3.20-related | CM.12 | CM is an alias of BA.2.3.20 |
| XBB.1.16-related | XBB.1.16.*, FU.* | XBB.1.16 descendants; FU is an alias of XBB.1.16.1 |
| XBB.1.5-related^ | XBB.1.5.* | XBB.1.5 descendants |
| XBB.1.9-related | XBB.1.9.*, FL.* | XBB.1.9 descendants; FL is an alias of XBB.1.9.1 |
| XBB.2.3-related | XBB.2.3.* | XBB.2.3 descendants |
| Other | XBB, XBB.1, XBB.2, XBB.2.11 | Other XBB assignments |

**\*Denotes the lineage itself and its assigned and relevant aliased descendants (eg. BA.2.25 group has lineages BA.2.75.1, BA.2.75.2, BM.1.13, *etc.*)**
**^A single record in April 2023 with Pango assignment “XBB.1.5 (consensus call)” is also included in the group**

**Table 2.** Summary of average coverage depth (x) and percent genome breadth above report depth threshold, from wf-artic results.

| **Batch (Month)** | **n Samples** | **Batch Average Coverage Depth (x)** | **Batch Average Coverage Breadth ≥ Reporting Threshold (%)** |
|---|---|---|---|
| **June 2023** | 9 | 43.2 | **22.2<sup>†</sup>** |
| **May 2023** | 5 | 21.8 | **7.7**<sup>\*</sup> |
| **Late Feb 2023** | 1 | 2.0 | **3.6**<sup>\*</sup> |
| **Early Feb 2023** | 6 | 4.0 | **4.7**<sup>\*</sup> |
| **Late Dec 2022** | 3 | 5.0 | **3.3**<sup>\*</sup> |
| **Early Dec 2022** | 4 | 6.5 | **14.7**<sup>\*</sup> |
| **Overall (Dec 2022-Jun 2023)** | 28 | 20.18 (Weighted Average) | **-** |

**<sup>†</sup> For June: Report threshold ≥ 20x. <sup>\*</sup> For other batches: Report threshold ≥ 10x**

**Table 3.** Variant call counts per batch (mean MNP/SNP/indel counts), from wf-artic results.

| **Batch (Month)** | **n Samples** | **Average MNPs** | **Average SNPs** | **Average Indels** |
|---|---|---|---|---|
| **June 2023** | 9 | 1.22 | 14.78 | 0.67 |
| **May 2023** | 5 | 1.40 | 5.80 | 0.20 |
| **Late Feb 2023** | 1 | 0.00 | 3.00 | 0.00 |
| **Early Feb 2023** | 6 | 0.00 | 2.00 | 0.00 |
| **Late Dec 2022** | 3 | 0.00 | 0.67 | 0.33 |
| **Early Dec 2022** | 4 | 0.00 | 3.25 | 0.25 |
| **Overall (Dec 2022-Jun 2023)** | 28 | 0.64 | 6.86 | 0.32 |

**MNP: multinucleotide polymorphism; SNP: single nucleotide polymorphism; indel: insertion and deletion**

Furthermore, 18 MNP calls, 192 SNP calls and 9 insertion/deletion calls across 28 samples, corresponding to means of 0.64, 6.86 and 0.32 calls per sample, respectively from the wf-artic were obtained (Supplementary Table S3). We observed that June 2023 had the highest mean SNP count (14.78), whereas May 2023 had the highest mean MNP count (1.40). These are counts of reported variant calls relative to the reference, rather than estimates of viral abundance or evolutionary rate.

### 3.2 Provisional lineage assignments using Nextclade web

Although various mutations could be detected in the long-read sequencing data, it was important to assess whether the wastewater sequences were coherent enough to provide lineage identification. Nextclade was used to assign clade and Pango lineage labels to 28 sequences. These were screened to yield a QC status of “bad” due to high ambiguous base (N) counts and are therefore reported as provisional classifications (Supplementary Tables S5 and S6, and summarized Table 4). Notably, XBB.1.16 was assigned to three sequences from May 2023 and two from June 2023. Overall, sample 6j_2148 received an XDB label (a recombinant Pango lineage formed from a genetic recombination event between Omicron sublineages) with 20,287 missing positions, corresponding to 32.2% coverage of the 29,903-position reference sequence. These outputs do not establish lineage abundance, persistence, or introduction events (Figure 2).

**Figure 2.**
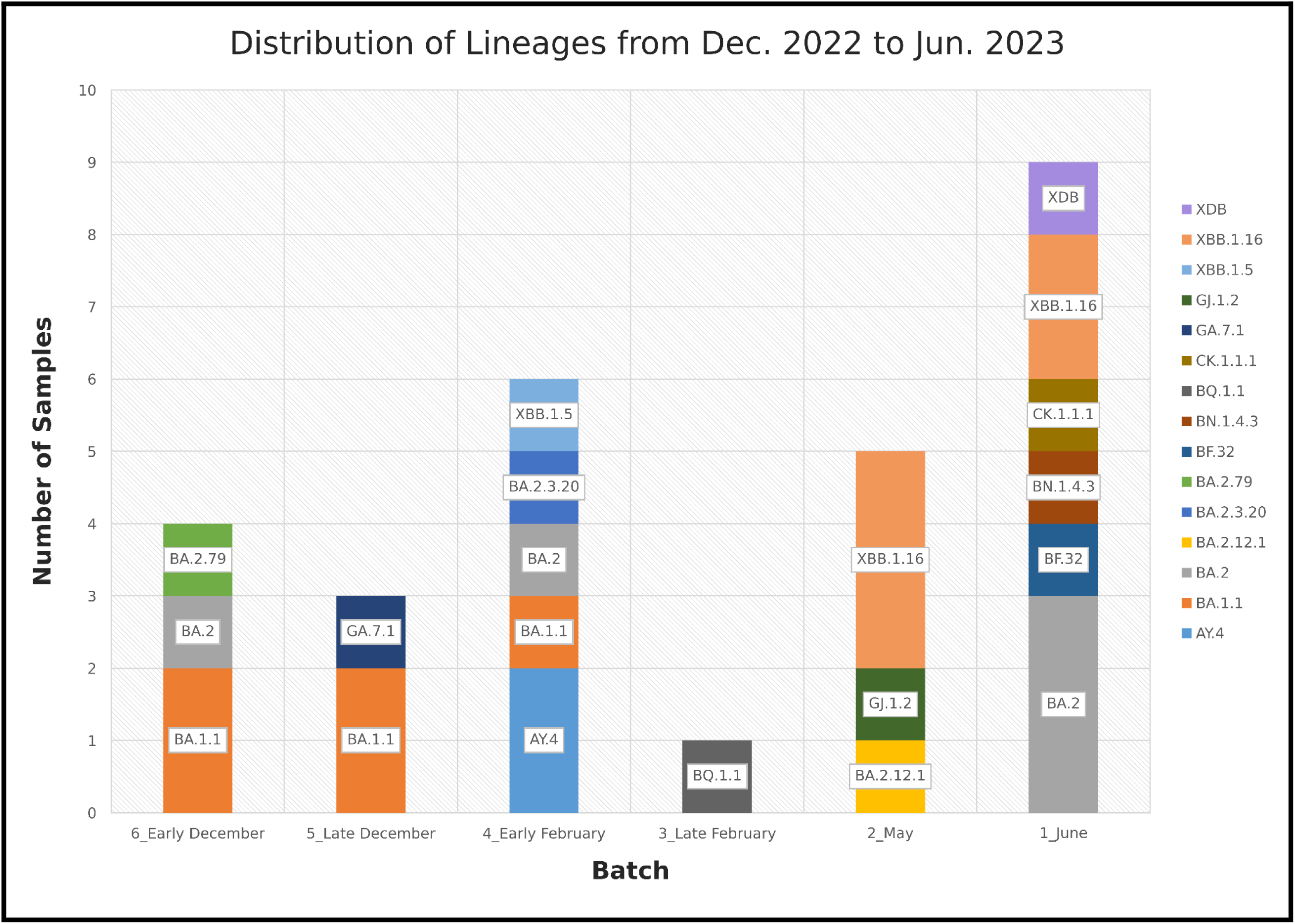
Counts of wastewater sample consensus sequences provisionally assigned to a Pango lineage by Nextclade web application per sample across the sequencing batches December 2022-June 2023 with each sample contributing to one lineage assignment. These counts do not estimate community-level prevalence or relative viral abundance. They describe the overall trend in the provisional lineage assignments per sample per batch, although interpretation is limited by low sequencing depth and limited genome breadth (plotted using matplotlib v3.10.8 and python3 v3.12.3).

**Table 4.** Provisional clade and Pango lineage assignments among wastewater samples (batch-wise, n = 28), from Nextclade web. The provisional distribution of SARS-CoV-2 Pango lineages and clades assigned in WBE samples per batch are indicative. Early December 2022 samples were assigned BA.1.1, BA.2 and BA.2.79. Early February 2023 notably saw AY.4 and XBB.1.5, while late February contained a single BQ.1.1 sample. By May 2023, XBB.1.16, BA.2.12.1, and GJ.1.2 were observed whereas in June, the lineage profile shifted to include BA.2, BF.32, CK.1.1.1, BN.1.4.3, XBB.1.16 and a recombinant XDB.

| **Batch (Month)** | **Assigned Lineage (Clade)** | **No of Samples\*** |
|---|---|---|
| **Early Dec 2022** | BA.1.1 (21K), BA.2 (21L), BA.2.79 (21L) | 4 |
| **Late Dec 2022** | BA.1.1 (21K), GA.7.1 (22F) | 3 |
| **Early Feb 2023** | AY.4 (21J), BA.1.1 (21K), BA.2 (21L), BA.2.3.20, (21L), XBB.1.5 (23A) | 6 |
| **Late Feb 2023** | BQ.1.1 (22E) | 1 |
| **May 2023** | BA.2.12.1 (22C), XBB.1.16 (23B), GJ.1.2 (23E) | 5 |
| **June 2023** | BA.2 (21L), BF.32 (22B), CK.1.1.1 (22B), BN.1.4.3 (22D), XBB.1.16 (23B), XDB<sup>**#**</sup> | 9 |
| **Total** | — | 28 |

**\*Per batch, not per listed lineage.**
**<sup>#</sup>Provisional label and does not establish recombinant ancestry.**

**Table 5.** Summarized lineage distributions of the clinical sequences.

| **Month, Year (n\*)** | **Number of distinct lineages** | **Most frequent^ Pango lineage (counts)** | **Distinct Pango lineage groups (counts)** |
|---|---|---|---|
| December, 2022 (n=17) | 12 | BA.2.75.3, BA.2.75.6, BA.5.1.18, XBB.1, XBB.2 (2 each) | BA.2.75 (10), BA.5 (3), Other (4) |
| January, 2023 (n=4) | 4 | BA.2.75.1, CM.12, XBB, XBB.1 (1 each) | BA.2.75 (1), BA.2.3.20 (1), Other (2) |
| February, 2023 (n=9) | 8 | XBB.1 (2) | BA.2.75 (3), XBB.1.16 (1), XBB.1.5 (1), XBB.1.9 (1), Other (3) |
| March, 2023 (n=40) | 11 | XBB.1.16 (22) | XBB.1.16 (30), XBB.1.5 (2), XBB.1.9 (2), XBB.2.3 (4), Other (2) |
| April, 2023 (n=512) | 29 | XBB.1.16 (294) | XBB.1.16 (447), XBB.1.5 (4), XBB.1.9 (8), XBB.2.3 (47), Other (6) |
| May, 2023 (n=229) | 24 | XBB.1.16 (140) | XBB.1.16 (208), XBB.1.5 (2), XBB.2.3 (18), Other (1) |

**\*The number of clinical sequences, total n=811.**
**^Frequency from the records**

### 3.3 Exploratory provisional phylogenetic placements showed distinct clades

Provisional placements onto the global phylogenetic tree showed interesting and distinct patterns. Sequencing coverage strongly influenced phylogenetic resolution, as assignments remain provisional without formal branch support. Samples collected in June 2023 achieved the highest average depth with ∼22% genome average coverage breadth exceeding 20x depth, whereas earlier monthly batches generally remained below 10x depth, except for a few samples (Supplementary Table S3). Correspondingly, variant call counts were markedly higher in the higher-coverage June batch exhibiting a mean of ∼15 SNPs compared to the lower mutation counts observed in earlier, lower-coverage months (Table 3, Supplementary Table S4). Regarding lineage assignments, ancestral BA.2 sub-lineages predominated in earlier sampling periods. However, XBB.1.16 was detected in May 2023 and recurred as one of the most frequent variants, along with BA.2, into June 2023 (Table 4). Overall, the distribution of provisional lineage assignments suggests a temporal shift from predominantly earlier Omicron-associated groups in December toward XBB-related groups in later batches, particularly XBB.1.5 in February and XBB.1.16 in May and June 2023 (Figure 3). Note that the recovered genomic signals currently limit the scope of definitive conclusions regarding lineage prevalence, replacement, or community-level transmission dynamics.

**Figure 3.**
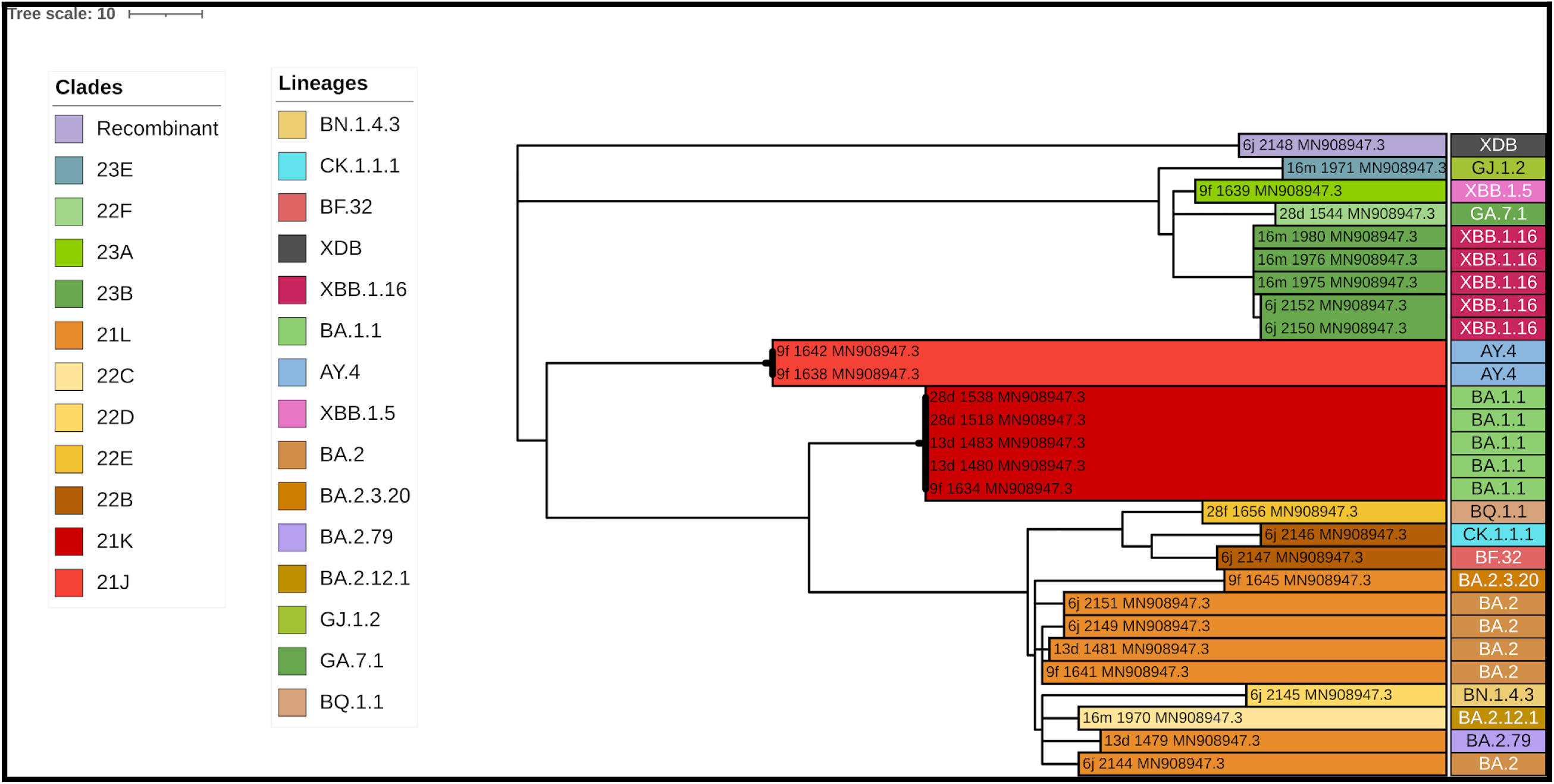
Pruned tree of samples placed on the Nextclade/Nextstrain Global tree with the Wuhan-Hu-1 as the reference sequence, mentioning the clades and the lineages. June 2023: samples with ID “6j”; May 2023: samples with ID “16m”; Late February 2023: sample with ID “28f”; Early February 2023: samples with ID “9f”; Late December 2022: samples with ID “28d”; Early December 2022: samples with ID “13d”.

Additional lineage deconvolution analyses using Freyja yielded Demix abundance estimates for 4 of the 5 May 2023 samples and all of June 2023 samples i.e. 13 demixed samples total. Subsequently, bootstrap percentile summaries were obtained for the May 2023 samples: 16m_1970 and 16m_1980. Similarly for June 2023 samples: 6j_2144, 6j_2145, 6j_2146, 6j_2147, 6j_2148, 6j_2149 and 6j_2151. Across the 13 demixed samples, genome coverage breadth at ≥10x ranged from 3.46% to 34.93%. In May 2023, Freyja assigned the highest estimated abundance to the XBB.2.3* group for sample 16m_1971 (95.48%) and to the XBB.1.16* group for samples 16m_1976 (85.20%) and 16m_1980 (83.87%). These group-level results were compatible with the corresponding provisional Nextclade assignments of GJ.1.2 and XBB.1.16, respectively. Sample 16m_1970 yielded a more distributed profile, including XBB* (21.12%) and XBB.1.5* (20.59%), differing from its consensus-based BA.2.12.1 assignment. In June 2023, XBB.1.16* was the leading estimated group in samples 6j_2145 (64.07%) and 6j_2150 (72.16%), while several other samples were predominantly assigned to broader Omicron or Other categories. For 6j_2148, the detailed Freyja output assigned XDB (99.23%), corresponding to the Other category in the summarized results. Although its bootstrap median was 99.29% (central 95% interval: 98.19–approximately 100%), genome breadth at ≥10x was 34.93%. The estimates differed in their bootstrap variability; for example, the XBB.1.16* estimate for 6j_2145 had a central 95% interval of 4.32–68.75%. These model-derived relative abundances were evaluated separately from the consensus lineage assignments and were not considered definitive measures of lineage composition because of the limited genome breadth and unsuccessful bootstrap analyses in some samples (Supplementary Table S7).

### 3.4 Clinical lineages show an overlap with wastewater derived lineages

Since the objective of the retrospective analysis was to evaluate surveillance utility of WBE based variant detection as a potential complementary to public clinical surveillance, the clinical dataset from GISAID was compared (as summarized in the tables below).

The clinical data showed variation in the represented lineage groups between December 2022 and May 2023. However, significant variations in the number of available records per month (ranging from 4 to 512) constrain concrete month-to-month comparisons. For example, the December 2022 dataset had 59% of the lineages represented by the BA.2.75-related group. Across January and February 2023, they showed a more mixed distribution and combined had a majority of XBB-related groups. Subsequently XBB.1.16-related groups comprised 75%, 87% and 91% clinical records in March, April and May 2023 respectively. Along with this, XBB.2.3-related groups comprised the second highest representations in the same months.

Comparison with the wastewater derived lineages displayed a partial overlap in lineage representation during the corresponding sampling periods. The December 2022 samples were provisionally assigned lineages BA.1.1, BA.2, BA.2.79 and GA.7.1 (an aliased descendant of XBB.1.17.1), contrasting with the BA.2.75-related majority in the clinical assignments. The February 2023 samples showed an overlap with the clinical dataset with the XBB.1.5 represented in both datasets although other wastewater assignments differed, along with that it additionally showed an overlap with the January 2023’s BA.2.3.20 clinical record. For May 2023, XBB.1.16 was represented in both datasets and the GJ.1.2 (an aliased XBB.2.3 descendant i.e. XBB.2.3.3.1.2) was also represented in both datasets. Overall these observations indicate partial and descriptive correspondence at broader lineage-group levels. However the comparison was restricted by differences in sampling coverages, unequal monthly representations and the provisional nature of the wastewater lineage assignments. Clinical records corresponding to June 2023 being absent further limited the comparison, as the wastewater samples of the same period had the highest average coverage.

## 4. Discussion

### 4.1 Variant Distribution in WBE was comparable to clinical data

The WBE analyses needed a comparator for discerning variants of concern. In this work, we show that the retrospective analysis of ONT wastewater sequencing data revealed temporal temporal variation in the provisional SARS-CoV-2 lineage assignments between December 2022 and June 2023. The earlier batches included assignments to Omicron sub-lineages such as BA.1.1, BA.2 and BA.2.79, whereas February 2023 included additional assignments such as AY.4, BA.2.3.30, BQ.1.1 and XBB.1.5. In May and June 2023, XBB-derived lineages, particularly XBB.1.16, were represented alongside other Omicron-related assignments (Table 4; Figure 2). These findings describe the distribution of consensus-based assignments among the processed samples rather than lineage prevalence or relative viral abundance.

Comparison with the 811 clinical SARS-CoV-2 sequences retrieved from GISAID for the Jaipur region showed partial qualitative correspondence at broader lineage-group levels (Table 5). Notably, three of the five May 2023 wastewater samples received the provisional XBB.1.16, while XBB.1.16 related lineages accounted for 208 of 229 available clinical sequences during the same month. The XBB.2.3-related group was also represented in both datasets. However, the December 2022 wastewater lineage assignments differed from the predominantly BA.2.75-related clinical records, and several additional wastewater assignments were not similarly represented in the corresponding clinical subsets. The absence of June 2023 records from the retrieved clinical dataset further restricted temporal comparison. Thus the wastewater analyses provide a descriptive indication of lineage-associated genomic signals that partially correspond with clinical surveillance, although differences in sampling, genomic completeness and sample representation prevent conclusions regarding population-level lineage prevalence or precise temporal succession.

### 4.2 Regional, national and international context of SARS-CoV-2 surveillance

State-level and national surveillance data corroborate the wastewater findings. INSACOG and WHO data show Omicron shifting from BA.2 to XBB in late 2022/early 2023, with XBB.1.16 first appearing in December 2022 (in Chennai, Tamil Nadu) and reaching 79% by late March 2023 (week 13, based on GISAID data) [26]. Similar dynamics were observed in Rajasthan clinical samples [27], highlighting wastewater sequencing as an accurate reflection of variant prevalence. Minor sub-lineages (e.g., BA.2.3.20, XBB.1.5) were also detected in wastewater, aligning with the fine-scale diversity captured in INSACOG reports further highlighting the valuable contributions that can be made by wastewater based monitoring (period between February 2023 to June 2023 https://ibdc.dbt.gov.in/insacog/statreportzonelineagegraph last accessed on November 17, 2026).

The lineage succession observed in Rajasthan wastewater, from early Omicron sub-lineages (BA.1.1, BA.2) through recombinant XBB variants to the emergence of XBB.1.16 by May–June 2023, mirrors trajectories documented in WBE surveillance programmes across geographically and economically diverse settings. A global analysis of 10,147 SARS-CoV-2 wastewater genomes spanning multiple continents confirmed that Omicron sub-lineage succession followed broadly consistent temporal patterns internationally, though with regional variation in timing and relative lineage prevalence [28]. In South Africa, a Low Middle Income Country (LMIC) context with surveillance infrastructure constraints comparable to India, wastewater sequencing documented similar concordant emergence of Omicron sub-lineages ahead of or concurrent with clinical reporting, reinforcing the utility of environmental surveillance in settings where clinical sequencing capacity is limited [29]. On the other hand, in the United States, National Wastewater Surveillance System data demonstrated strong positive correlations between wastewater-detected lineage proportions and clinical sequencing data across all major Omicron-surveillance reliably with Spearman coefficients ranging from 0.46 to 0.94, confirming that amplicon-based wastewater surveillance program reliably mirrors clinical variant dynamics at national scale [30]. A broader interpretive review of global WBE programmes across the Netherlands, Australia, Japan, India, Spain and the USA further corroborates that wastewater consistently captures variant diversity beyond what clinical testing alone reflects, particularly in our case as observed [31]. These international studies demonstrate the potential of wastewater genomic surveillance to characterize broader SARS-CoV-2 lineage trends. The partial correspondence observed in the present retrospective Rajasthan dataset is consistent with this broader surveillance context although constrained by the limited genome recovery, differences in sampling strategies and uneven overlaps. Taken together, these international parallels confirm that they are not anomalous but rather representative of global Omicron-era lineage turnover.

### 4.3 XBB.1.16 and other lineages in wastewater surveillance

As previously noted, XBB.1.16 showed an approximate 12% increase in analyzed Indian sequences during March and April 2023, leading to its designation as a Variant of Interest on April 17, 2023 [32]. Similarly, the clinical dataset examined in this study identified XBB.1.16-related lineages in 208 of 229 available Jaipur sequences during May 2023 (Table 5). Against this surveillance context, provisional XBB.1.16 assignments in wastewater samples show partial qualitative correspondence with contemporaneous clinical lineage representation, though low genome coverage prevents confirmation of relative abundance or community-level prevalence. Phylogenetic placement via Nextclade indicated that the wastewater genomes cluster within established global clades (e.g., XBB.1.16 in clade 23B). The XBB.1.16 sequences split into two distinct sub-clusters for their provisional assignments (May vs. June 2023), with BA.2 samples appearing across distinct branches. A separate branch represented the recombinant XDB sample, suggesting a unique outlier from prevailing XBB lineages. The results also offer key insights into coverage and quality from wastewater sampling. June samples achieved a sample-level mean coverage depth of 43x and 22.2% coverage breadth above 20x read depth, whereas earlier batches (<10x coverage) produced weakly supported assignments that potentially masked subtle viral diversity. However, certain interpretation limits remain. Close SNP-level similarity among some samples means individual transmission events cannot be resolved due to wastewater mixing and sample aggregation. Additionally, Freyja analysis provided a complementary estimate of lineage composition based on read-level variant frequency information (Supplementary Table S7). A broad correspondence between Nextclade assignments, Freyja lineage groups, and INSACOG data was observed for select May and June samples particularly those associated with XBB.1.16 and XBB.2.3-related groups while other samples yielded differing assignments.

Beyond the present dataset, wastewater genomic surveillance offers a potentially resource-efficient complement to individual-level clinical sequencing by evaluating the viral signals contributed by multiple individuals within a catchment [4,5,18,29]. Such surveillance may capture contributions from infected individuals who are asymptomatic, presymptomatic or not represented in routine clinical surveillance efforts, as demonstrated by previous studies for potential of WBE to provide early indications of changing community transmission before corresponding clinical trends become apparent [18,29]. Overall, the “Midnight” protocol enabled rapid, flexible, population-level surveillance, potentially capturing asymptomatic cases. Our work is not without limitations, as several challenges remain for optimizing this method in surveillance. For example, we observed uneven coverage, possibly due to primer drop-out and mixed-sample complexity, which limited sequencing depth. Additionally, external variables such as uneven shedding, collection site differences, and weather conditions can hinder accurate frequency estimates. Despite these limitations, our data suggested instances where WBE monitoring aligned with the identification of previously reported variants from clinical samples. Moreover, the identification of the XDB recombinant, which was absent from national surveillance data at the time, further highlights the value of comprehensive sequencing in revealing unexpected lineages. Given the continued evolution of variants, this transferable workflow provides a critical foundation for regional preparedness and long-term respiratory pathogen monitoring.

## Conclusions

The WBE-based ONT sequencing has enabled high-resolution pathogen surveillance, allowing detection of novel mutations and community-level prevalence. In this analysis, we observed variable genome recovery across the analyzed samples, with reported sample-level mean sequencing depths ranging from 1x to 69x. Consensus-based Nextclade analysis yielded assignments, deemed provisional due to limiting coverage depths and breadths spanning earlier Omicron sub-lineages and XBB-derived lineages, including XBB.1.16, showing a partial qualitative correspondence to available clinical surveillance records. Additionally, Freyja analyses of select samples from May and June 2023 provided supporting lineage-group abundance estimates, although limited genome breadth and uneven bootstrap success across samples constrained their interpretation. These findings highlight both the potential of ONT-based wastewater sequencing as a complementary genomic surveillance approach at the community level and the importance of sequencing completeness.

## Data Availability

The raw metatranscriptomic data is available through NCBIs Bioproject id PRJNA1440419.

https://www.ncbi.nlm.nih.gov/bioproject/?term=PRJNA1440419

## Acknowledgements

We gratefully acknowledge all data contributors, i.e. the Authors and their Originating laboratories responsible for obtaining the specimens, and their Submitting laboratories for generating the genetic sequence and metadata and sharing via the GISAID Initiative, on which this research is based. The authors are thankful and express their gratitude to SERB-DST for supporting this work with a financial grant.

## CRediT statement

**AN**: Conceptualization, WBE Experiment Design, Experimentation, Data Analysis, pipeline refinement, Manuscript Preparation, Co-PI SERB funded project

**DM**: Methodology, Data Analysis, Pipeline development, Writing - Original Draft

**ABG**: Mentorship, Experiment Design, Co-PI SERB funded project

**SA**: WBE Experiment, conceptualization, Fund acquisition, PI SERB funded project

**PS**: Data Analysis, Reviewing, Mentorship and proofread the manuscript, Co-PI SERB funded project

## Data Availability

### Supplementary Materials

1. <u>File S1</u> - Workflow and tool versions, figures and tables

2. <u>Data S1</u> - Consensus FASTA file for 106 samples across the batches, March samples not present

3. <u>Data S2</u> - Consensus FASTA file for 28 downstream analysed samples

4. <u>Data S3</u> - VCF file for the sample’s variant count call records

5. <u>Data S4</u> - JSON output file from Nextclade web

6. <u>Data S5</u> - Newick (.nwk) format pruned phylogenetic tree of 28 samples placed on the global reference tree

7. <u>Data S6</u> - GISAID generated supplemental table with the EPI-SET-ID.

The raw metatranscriptomic data is available through NCBI’s Bioproject id: PRJNA1440419.

