## Supplementary_Files for "A retrospective bioinformatics analysis of SARS-CoV-2 wastewater amplicons using long-read sequencing data for evaluating potential variant surveillance in Rajasthan, India": SUPPLEMENTARY_DATA_S6_GISAID_DATASET.pdf

### Supplementary Appendix

All genome sequences and associated metadata supporting the findings of this study can be accessed through the persistent digital object identifier https://doi.org/10.55876/gis8.261103vs

In addition to the minted DOI, GISAID also communicates the aggregation of GISAID accession numbers (EPI_ISL_IDs) through the corresponding EPI_SET_261103vs identifier to facilitate both, the acknowledgment of all data contributors and the direct retrieval of the underlying data from GISAID used in this study.

#### hCoV-19 Virus Data Summary

| GISAID Identifier | Digital Object Identifier | Number of individual viruses | Data Collection range | Number of countries/territories |
| --- | --- | --- | --- | --- |
| EPI_SET_261103vs | https://doi.org/10.55876/gis8.261103vs | 811 | 2022-12-23 to 2023-05-16 | 1 |
