## Supplementary_Files for "A retrospective bioinformatics analysis of SARS-CoV-2 wastewater amplicons using long-read sequencing data for evaluating potential variant surveillance in Rajasthan, India": SUPPLEMENTARY_FILE_S1_Figures _and_Tables.docx

*Corresponding authors - [sudiptiarora@gmail.com](mailto:sudiptiarora@gmail.com); [Prash.s@jaipur.manipal.edu](mailto:Prash.s@jaipur.manipal.edu)

COMPLETE SUPPLEMENTARY MATERIAL PACKAGE INCLUDES:

1. File S1 - Workflow and tool versions, figures and tables (this file)
2. Data S1 - Consensus FASTA file for 106 samples across the batches, March samples absent
3. Data S2 - Consensus FASTA file for 28 downstream analysed samples
4. Data S3 - VCF file for the sample’s variant count call records
5. Data S4 - JSON output file from Nextclade web
6. Data S5 - Newick (.nwk) format pruned phylogenetic tree of 28 samples placed on the global reference tree
7. Data S6 - GISAID generated supplemental table for the clinical dataset with the EPI-SET-ID (EPI_SET_261103vs; accessible at <https://doi.org/10.55876/gis8.261103vs>).

**Section A: Analysis details, Software Versions and Input Parameters**

Analyses and parameters

Analyses of the sample FASTQs were performed on the EPI2ME desktop application with the wf-artic workflow. Following the failure of workflow integrated Pangolin to assign lineage, the resulting consensus sequences (process pertaining only to the filtered samples) were passed to Nextclade web. Version and parameter details given below.

1. EPI2ME wf-artic, version 1.3.0

Associated tools:

ARTIC	: 1.3.0

Minimap2	: 2.18-r1015

Medaka	: 1.12.1

bcftools and samtools	: 1.17 and 1.18 respectively

Pangolin	: 4.3.1(pangolin-data 1.33)

Scorpio and constellations	: 0.3.19 and 0.1.12 respectively

Workflow integrated Nextclade	: 3.8.2

Workflow parameters:

Reference sequence	: SARS-CoV-2 Wuhan-Hu-1; GenBank MN908947.3

Primer scheme	: SARS-CoV-2 Midnight-ONT/V3

Read-length window	: 150–3,000 bp

ARTIC normalization (--normalise)	: 200

Maximum soft clip (--max-softclip-length)	: 50 bp

Coverage-reporting depth (report_depth)	: 10 (December 2022, February, March and May 2023); 20 (June 2023)

ARTIC / Pangolin threads	: 10

Basecall-model identifier in FASTQ metadata	: 2021-05-17_dna_r9.4.1_minion_384_d37a2ab9

Workflow basecaller-configuration override	: dna_r9.4.1_e8_fast@v3.4; passed to Medaka as dna_r9.4.1_e8_fast@v3.4:consensus

The basecaller-configuration override selected the downstream Medaka model; it did not re-basecall the supplied

FASTQ reads. The coverage-reporting depth controls the threshold displayed in workflow summaries and is not itself

a sequence-exclusion or consensus-masking criterion.

2. Nextclade web (https://clades.nextstrain.org/), version 3.14.1

Dataset: nextstrain/sars-cov-2/wuhan-hu-1/orfs

3. Interactive Tree Of Life (iTOL, https://itol.embl.de/), version 6

Filtering Details and Filtered Runs:

Following the initial analyses, samples with zero reported genome breadth ≥10x or a workflow-integrated Nextclade consensus-alignment error (described below) were excluded from the re-run. Out of 112 samples 28 were retained and they had Pangolin lineage “Unassigned” and qc_status “fail”.

The samples of June 2023 batch all had passed the above mentioned filtering criteria thus were not re-run and passed directly onto Nextclade web for lineage assignments.

Example error: "*When processing sequence #3 '29ma_1847 MN908947.3': When calculating seed matches: Unable to align: seed alignment was unable to find any matches that are long enough. Only matches of at least 40 nucleotides long are considered (configurable using 'min match length' CLI flag or dataset property). This is likely due to low quality of the provided sequence, or due to using incorrect reference sequence.*"

This is a Nextclade consensus-alignment error; it is distinct from read mapping in Minimap2.

This is summarized in the table below.

**Table S1. Summary of the initial and filtered run sample counts**

| Batch | Initial Run Sample Count | Filtered Run Sample Count | Retained Sample IDs passed to Nextclade web (count) |
| --- | --- | --- | --- |
| Early December (2022) | 8 | 4 | 13d_1479, 13d_1480, 13d_1481, 13d_1483 (4) |
| Late December (2022) | 35 | 3 | 28d_1518, 28d_1538, 28d_1544 (3) |
| Early February (2023) | 12 | 6 | 9f_1634, 9f_1638, 9f_1639, 9f_1641, 9f_1642, 9f_1645 (6) |
| Late February (2023) | 19 | 1 | 28f_1656 (1) |
| March (2023) | 6 | 0 | - |
| May (2023) | 23 | 5 | 16m_1970, 16m_1971, 16m_1975, 16m_1976, 16m_1980 (5) |
| June (2023)* | 9 | 9 | 6j_2144, 6j_2145, 6j_2146, 6j_2147, 6j_2148, 6j_2149, 6j_2150, 6j_2151, 6j_2152 (9) |
| Total | 112 | 28 | 112 Input; 28 final passed downstream |

*not re-run; passed the above mentioned filtering criteria, thus passed downstream directly downstream

**Section B: Figures and Tables**

***Supplementary Figure S1: Sites Selected for sample collection across Jaipur city***

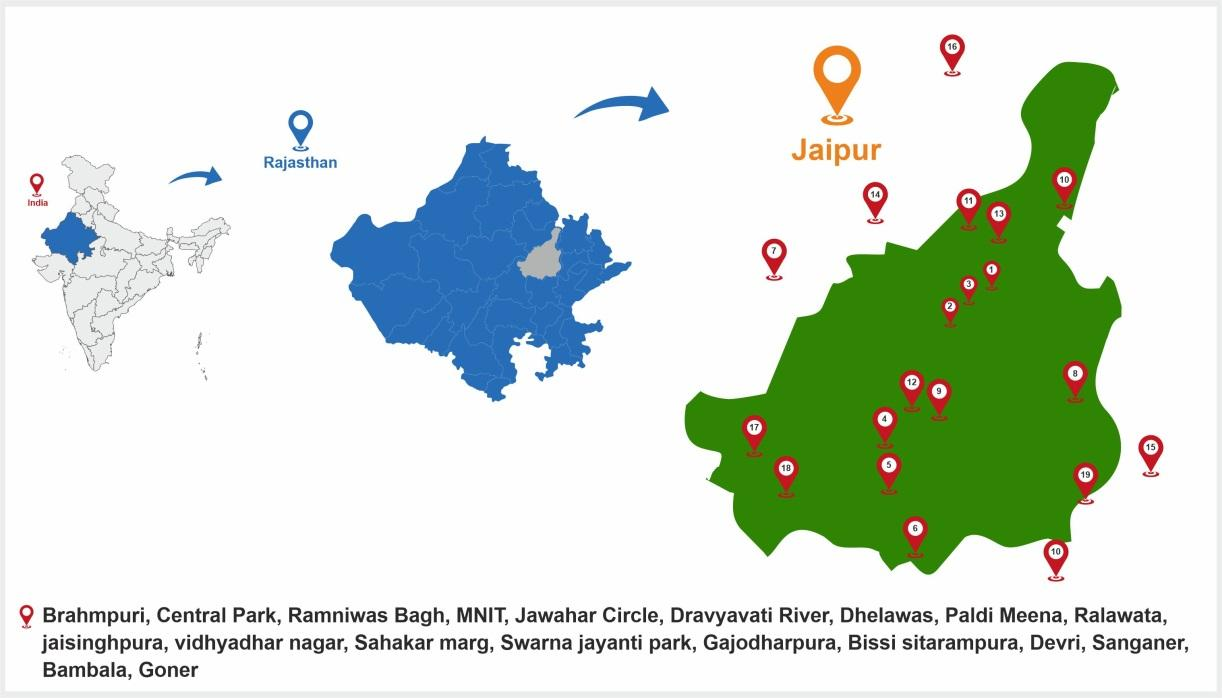

***Supplementary Table S2: Details of Sampling Sites***

| **S.No.** | **Sample** | **Coordinates** | **Type of tertiary treatment** | **Dosage & contact time of tertiary treatment** | **Design capacity** |
| --- | --- | --- | --- | --- | --- |
| 1 | Ralawata STP | 26.76873° N, 75.93092° E | Activated Sludge Process | Cl2 (hypochlorite) | 30 MLD |
| 2 | Central Park Garden STP | 26.9048° N, 75.8073° E | Sequencing Batch Reactors | Cl2 (bleach powder) | 1 MLD |
| 3 | Ramniwas Garden, STP | 26.8963° N, 75.8100° E | Moving bed Bioreactor | UV | 1 MLD |
| 4 | MNIT STP | 26.8640° N, 75.8108° E | Moving bed Bioreactor | Cl2 (hypochlorite) | 1 MLD |
| 5 | Jawahar Circle Garden STP | 26° 50′ 29″ N, 75° 48′ 0″ E | Moving bed Bioreactor | UV | 1 MLD |
| 6 | Bharampuri STP | 26.9373° N, 75.8250° E | Sequencing Batch Reactors | No treatment | 27 MLD |
| 7 | Dhelawas STP | 27.3735° N, 75.8926° E | Activated Sludge Process | No treatment | 65 MLD |
| 8 | Paldi Meena STP | 26.8759° N, 75.8945° E | Sequencing Batch Reactors | No treatment | 3 MLD |
| 9 | VGU STP | 26.8118° N 75.8899 ° E | Response pending | Response pending |  |
| 10 | Sahakar Marg STP | 26.8918° N, 75.7938°E | Sequencing Batch Reactors | No treatment | 1 MLD |
| 11 | Jai Singhpura kho STP | 26.84063° N, 75.88546° E | Sequencing Batch Reactors | No treatment | 50MLD |
| 12 | Apex Hospital STP | 26.8557° N, 75.8247° E | No treatment | No treatment | Manhole |
| 13 | Forties Hospital STP | 26.8463° N, 75.8034° E | Moving bed Bioreactor | No treatment | 110 KLD |
| 14 | Jal Mahal Lake surface sample | 26.9536° N, 75.8461° E | No treatment | No treatment | Surface water |
| 15 | Dr. B. Lal Institute of Biotechnology Vermifiltration STP | 26.85697° N, 75.82749° E | Bioremediation | No treatment | 5 KLD |
| 16 | Dr. B. Lal Institute of Biotechnology STP | 26.85697° N, 75.82749° E | BiokubeTM | No treatment | 15 KLD |
| 17 | Kiron ki dhani STP | 26.8067° N, 75.7600° E | Response pending | Response pending |  |
| 18 | Sawarn Jyanti Park STP | 26.9615° N, 75.7970° E | Moving bed Bioreactor | Double Media Filter | 1MLD |

***Supplementary Table S3. wf-artic derived per-sample genome coverage metrics***

| **Year** | **Batch** | **Sample ID** | **Genome Average Coverage Depth (x)** | **Genome Coverage Breadth** $\geq$ **Reporting Threshold (%)** | **Reporting Threshold (x)** |
| --- | --- | --- | --- | --- | --- |
| 2022 | Early Dec | 13d_1479 | 13 | 17.7 | 10 |
| 2022 | Early Dec | 13d_1480 | 3 | 13.2 | 10 |
| 2022 | Early Dec | 13d_1481 | 8 | 21.5 | 10 |
| 2022 | Early Dec | 13d_1483 | 2 | 6.3 | 10 |
| 2022 | Late Dec | 28d1518 | 1 | 2.7 | 10 |
| 2022 | Late Dec | 28d1538 | 8 | 3.5 | 10 |
| 2022 | Late Dec | 28d1544 | 6 | 3.6 | 10 |
| 2023 | Early Feb | 9f_1634 | 4 | 3.6 | 10 |
| 2023 | Early Feb | 9f_1638 | 2 | 5.5 | 10 |
| 2023 | Early Feb | 9f_1639 | 7 | 7.1 | 10 |
| 2023 | Early Feb | 9f_1641 | 7 | 3.7 | 10 |
| 2023 | Early Feb | 9f_1642 | 1 | 4.7 | 10 |
| 2023 | Early Feb | 9f_1645 | 3 | 3.7 | 10 |
| 2023 | Late Feb | 28f_1656 | 2 | 3.6 | 10 |
| 2023 | May | 16m_1970 | 19 | 7.2 | 10 |
| 2023 | May | 16m_1971 | 13 | 3.5 | 10 |
| 2023 | May | 16m_1975 | 9 | 3.5 | 10 |
| 2023 | May | 16m_1976 | 29 | 11 | 10 |
| 2023 | May | 16m_1980 | 39 | 13.4 | 10 |
| 2023 | Jun | 6j_2144 | 67 | 31.4 | 20 |
| 2023 | Jun | 6j_2145 | 50 | 25.9 | 20 |
| 2023 | Jun | 6j_2146 | 32 | 18.6 | 20 |
| 2023 | Jun | 6j_2147 | 69 | 23.5 | 20 |
| 2023 | Jun | 6j_2148 | 60 | 32.1 | 20 |
| 2023 | Jun | 6j_2149 | 26 | 20.3 | 20 |
| 2023 | Jun | 6j_2150 | 30 | 18.9 | 20 |
| 2023 | Jun | 6j_2151 | 51 | 25.9 | 20 |
| 2023 | Jun | 6j_2152 | 4 | 3.5 | 20 |

Sample-level reported depth and genome breadth at the stated reporting threshold for 28 retained records. June uses 20x and other batches 10x. For example, a single entry would be read as: “Sample 13d_1479: 13x genome average coverage depth with 17.7% of genome (breadth) above 10x depth”

***Supplementary Table S4. wf-artic derived per-sample variant call counts***

| **Year** | **Batch** | **Sample_ID** | **MNPs** | **SNPs** | **indels** |
| --- | --- | --- | --- | --- | --- |
| 2022 | Early Dec | 13d_1479 | 0 | 11 | 1 |
| 2022 | Early Dec | 13d_1480 | 0 | 0 | 0 |
| 2022 | Early Dec | 13d_1481 | 0 | 2 | 0 |
| 2022 | Early Dec | 13d_1483 | 0 | 0 | 0 |
| 2022 | Late Dec | 28d1518 | 0 | 0 | 1 |
| 2022 | Late Dec | 28d1538 | 0 | 0 | 0 |
| 2022 | Late Dec | 28d1544 | 0 | 2 | 0 |
| 2023 | Early Feb | 9f_1634 | 0 | 1 | 0 |
| 2023 | Early Feb | 9f_1638 | 0 | 1 | 0 |
| 2023 | Early Feb | 9f_1639 | 0 | 4 | 0 |
| 2023 | Early Feb | 9f_1641 | 0 | 4 | 0 |
| 2023 | Early Feb | 9f_1642 | 0 | 1 | 0 |
| 2023 | Early Feb | 9f_1645 | 0 | 1 | 0 |
| 2023 | Late Feb | 28f_1656 | 0 | 3 | 0 |
| 2023 | May | 16m_1970 | 0 | 3 | 0 |
| 2023 | May | 16m_1971 | 1 | 3 | 0 |
| 2023 | May | 16m_1975 | 1 | 2 | 0 |
| 2023 | May | 16m_1976 | 2 | 7 | 0 |
| 2023 | May | 16m_1980 | 3 | 14 | 1 |
| 2023 | Jun | 6j_2144 | 2 | 34 | 1 |
| 2023 | Jun | 6j_2145 | 1 | 13 | 1 |
| 2023 | Jun | 6j_2146 | 1 | 12 | 1 |
| 2023 | Jun | 6j_2147 | 1 | 8 | 1 |
| 2023 | Jun | 6j_2148 | 2 | 18 | 1 |
| 2023 | Jun | 6j_2149 | 1 | 8 | 0 |
| 2023 | Jun | 6j_2150 | 1 | 9 | 1 |
| 2023 | Jun | 6j_2151 | 1 | 29 | 0 |
| 2023 | Jun | 6j_2152 | 1 | 2 | 0 |

Per-sample MNP, SNP and indel call counts from the wf-artic report tables, derived there from bcftools stats. (MNPs: Multinucleotide Polymorphisms; SNPs: Single Nucleotide Polymorphisms; indels; insertions and deletions).

***Supplementary Table S5. Nextclade-web based per-sample metrics for the 28 samples.***

| **Year** | **Batch** | **Sample ID** | **Nextclade Clade** | **Pango Lineage** | **QC Status** | **Nextclade Reported Coverage (%)^** | **Total SNPs** | **Total Deletions** | **Total Insertions** | **Missing Positions (Ns)** |
| --- | --- | --- | --- | --- | --- | --- | --- | --- | --- | --- |
| 2022 | Early Dec | 13d_1479 | 21L | BA.2.79 | bad | 15.02 | 11 | 9 | 0 | 25413 |
| 2022 | Early Dec | 13d_1481 | 21L | BA.2 | bad | 13.46 | 2 | 0 | 0 | 25879 |
| 2022 | Early Dec | 13d_1480 | 21K | BA.1.1 | bad | 3.28 | 0 | 0 | 0 | 28922 |
| 2022 | Early Dec | 13d_1483 | 21K | BA.1.1 | bad | 4.24 | 0 | 0 | 0 | 28636 |
| 2022 | Late Dec | 28d_1518 | 21K | BA.1.1 | bad | 0.99 | 0 | 4 | 0 | 29608 |
| 2022 | Late Dec | 28d_1538 | 21K | BA.1.1 | bad | 3.46 | 0 | 0 | 0 | 28868 |
| 2022 | Late Dec | 28d_1544 | 22F | GA.7.1 | bad | 3.67 | 2 | 0 | 0 | 28807 |
| 2023 | Early Feb | 9f_1634 | 21K | BA.1.1 | bad | 3.64 | 1 | 0 | 0 | 28816 |
| 2023 | Early Feb | 9f_1638 | 21J | AY.4 | bad | 3.73 | 1 | 0 | 0 | 28787 |
| 2023 | Early Feb | 9f_1639 | 23A | XBB.1.5 | bad | 7.05 | 4 | 0 | 0 | 27795 |
| 2023 | Early Feb | 9f_1641 | 21L | BA.2 | bad | 3.75 | 4 | 0 | 0 | 28781 |
| 2023 | Early Feb | 9f_1642 | 21J | AY.4 | bad | 1.11 | 1 | 0 | 0 | 29570 |
| 2023 | Early Feb | 9f_1645 | 21L | BA.2.3.20 | bad | 3.73 | 1 | 0 | 0 | 28787 |
| 2023 | Late Feb | 28f_1656 | 22E | BQ.1.1 | bad | 3.48 | 3 | 0 | 0 | 28863 |
| 2023 | May | 16m_1970 | 22C | BA.2.12.1 | bad | 7.17 | 3 | 0 | 0 | 27758 |
| 2023 | May | 16m_1971 | 23E | GJ.1.2 | bad | 3.46 | 6 | 0 | 0 | 28869 |
| 2023 | May | 16m_1976 | 23B | XBB.1.16 | bad | 10.99 | 13 | 0 | 0 | 26618 |
| 2023 | May | 16m_1975 | 23B | XBB.1.16 | bad | 3.46 | 5 | 0 | 0 | 28869 |
| 2023 | May | 16m_1980 | 23B | XBB.1.16 | bad | 13.48 | 20 | 9 | 0 | 25872 |
| 2023 | Jun | 6j_2144 | 21L | BA.2 | bad | 31.42 | 40 | 9 | 0 | 20506 |
| 2023 | Jun | 6j_2145 | 22D | BN.1.4.3 | bad | 26 | 16 | 9 | 0 | 22128 |
| 2023 | Jun | 6j_2146 | 22B | CK.1.1.1 | bad | 18.64 | 15 | 9 | 0 | 24328 |
| 2023 | Jun | 6j_2147 | 22B | BF.32 | bad | 23.56 | 11 | 9 | 0 | 22857 |
| 2023 | Jun | 6j_2149 | 21L | BA.2 | bad | 20.34 | 11 | 0 | 0 | 23822 |
| 2023 | Jun | 6j_2148 | recombinant* | XDB | bad | 32.16 | 24 | 9 | 0 | 20287 |
| 2023 | Jun | 6j_2150 | 23B | XBB.1.16 | bad | 18.92 | 12 | 9 | 0 | 24246 |
| 2023 | Jun | 6j_2152 | 23B | XBB.1.16 | bad | 3.42 | 5 | 0 | 0 | 28879 |
| 2023 | Jun | 6j_2151 | 21L | BA.2 | bad | 26 | 32 | 0 | 0 | 22127 |

^Coverage (%) is the `Cov.` value reported by Nextclade Web v3.14.1 for each wf-artic consensus sequence aligned to the Wuhan-Hu-1 reference (MN908947.3). The adjacent Missing Positions (Ns) column reports the number of missing nucleotides.

*Tool reported label, does not establish recombinant ancestry
Provisional Nextclade clade and Pango lineage labels and associated QC for 28 retained wastewater consensus sequences. All records have bad QC flags due to low coverage breadth (. Total SNPs (Single Nucleotide Polymorphisms) denote substituted nucleotide positions; deletion and insertion totals denote nucleotide counts, not event counts.

***Supplementary Table S6. wf-artic BAM and Nextclade-web based per-sample metrics for all batches.***

| **Sample ID** | **Batch** | **Primary mapped reads** | **Mean depth (x)** | **Median depth (x)** | **Breadth** $\geq$ **1x (%)** | **Breadth** $\geq$ **10x (%)** | **Breadth** $\geq$ **20x (%)** | **Ns (%)** | **N% source** | **Nextclade QC / reasons** | **Provisional Pango lineage** | **Lineage confidence** | **Retained in reported tree** |
| --- | --- | --- | --- | --- | --- | --- | --- | --- | --- | --- | --- | --- | --- |
| 13d_1479 | Early Dec 2022 | 851 | 13.1832 | 0 | 34.24 | 17.69 | 14.74 | 85.01 | Nextclade input | bad: missingData bad | BA.2.79 | Unquantified; provisional | Yes |
| 13d_1480 | Early Dec 2022 | 225 | 2.8526 | 0 | 27.19 | 12.9 | 3.3 | 96.72 | Nextclade input | bad: missingData bad | BA.1.1 | Unquantified; provisional | Yes |
| 13d_1481 | Early Dec 2022 | 546 | 7.8319 | 0 | 37.21 | 21.34 | 13.51 | 86.54 | Nextclade input | bad: missingData bad | BA.2 | Unquantified; provisional | Yes |
| 13d_1483 | Early Dec 2022 | 167 | 2.4216 | 0 | 20.53 | 6.26 | 4.22 | 95.76 | Nextclade input | bad: missingData bad | BA.1.1 | Unquantified; provisional | Yes |
| 28d_1508 | Late Dec 2022 | 2 | 0.0653 | 0 | 6.53 | 0 | 0 | 100 | wf-artic report | NA: sample excluded | NA | NA: sample excluded | No |
| 28d_1509 | Late Dec 2022 | 72 | 1.2529 | 0 | 3.58 | 3.34 | 2.39 | 97.6 | wf-artic report | NA: sample excluded | NA | NA: sample excluded | No |
| 28d_1510 | Late Dec 2022 | 3 | 0.0618 | 0 | 6.18 | 0 | 0 | 100 | wf-artic report | NA: sample excluded | NA | NA: sample excluded | No |
| 28d_1511 | Late Dec 2022 | 9 | 0.1464 | 0 | 14.64 | 0 | 0 | 100 | wf-artic report | NA: sample excluded | NA | NA: sample excluded | No |
| 28d_1512 | Late Dec 2022 | 6 | 0.0613 | 0 | 5.42 | 0 | 0 | 100 | wf-artic report | NA: sample excluded | NA | NA: sample excluded | No |
| 28d_1513 | Late Dec 2022 | 3 | 0.0611 | 0 | 6.11 | 0 | 0 | 100 | wf-artic report | NA: sample excluded | NA | NA: sample excluded | No |
| 28d_1514 | Late Dec 2022 | 4 | 0.0581 | 0 | 5.81 | 0 | 0 | 100 | wf-artic report | NA: sample excluded | NA | NA: sample excluded | No |
| 28d_1515 | Late Dec 2022 | 2 | 0.0318 | 0 | 3.18 | 0 | 0 | 100 | wf-artic report | NA: sample excluded | NA | NA: sample excluded | No |
| 28d_1516 | Late Dec 2022 | 7 | 0.1444 | 0 | 13.01 | 0 | 0 | 100 | wf-artic report | NA: sample excluded | NA | NA: sample excluded | No |
| 28d_1517 | Late Dec 2022 | 1 | 0.0042 | 0 | 0.42 | 0 | 0 | 100 | wf-artic report | NA: sample excluded | NA | NA: sample excluded | No |
| 28d_1518 | Late Dec 2022 | 55 | 0.7018 | 0 | 19.11 | 2.65 | 0.93 | 99.03 | Nextclade input | bad: missingData bad, frameShifts mediocre | BA.1.1 | Unquantified; provisional | Yes |
| 28d_1519 | Late Dec 2022 | 0 | 0 | 0 | 0 | 0 | 0 | 100 | wf-artic report | NA: sample excluded | NA | NA: sample excluded | No |
| 28d_1520 | Late Dec 2022 | 1 | 0.0184 | 0 | 1.84 | 0 | 0 | 100 | wf-artic report | NA: sample excluded | NA | NA: sample excluded | No |
| 28d_1521 | Late Dec 2022 | NA | NA | NA | NA | NA | NA | 100 | wf-artic report | NA: sample excluded | NA | NA: sample excluded | No |
| 28d_1522 | Late Dec 2022 | 32 | 0.5828 | 0 | 11.72 | 3.53 | 0 | 100 | wf-artic report | NA: sample excluded | NA | NA: sample excluded | No |
| 28d_1523 | Late Dec 2022 | 16 | 0.3175 | 0 | 27.14 | 0 | 0 | 100 | wf-artic report | NA: sample excluded | NA | NA: sample excluded | No |
| 28d_1524 | Late Dec 2022 | 7 | 0.1357 | 0 | 11.73 | 0 | 0 | 100 | wf-artic report | NA: sample excluded | NA | NA: sample excluded | No |
| 28d_1536 | Late Dec 2022 | 2 | 0.0139 | 0 | 1.39 | 0 | 0 | 100 | wf-artic report | NA: sample excluded | NA | NA: sample excluded | No |
| 28d_1537 | Late Dec 2022 | 6 | 0.1216 | 0 | 11.03 | 0 | 0 | 100 | wf-artic report | NA: sample excluded | NA | NA: sample excluded | No |
| 28d_1538 | Late Dec 2022 | 398 | 7.6004 | 0 | 3.46 | 3.46 | 3.46 | 96.54 | Nextclade input | bad: missingData bad | BA.1.1 | Unquantified; provisional | Yes |
| 28d_1539 | Late Dec 2022 | 0 | 0 | 0 | 0 | 0 | 0 | 100 | wf-artic report | NA: sample excluded | NA | NA: sample excluded | No |
| 28d_1540 | Late Dec 2022 | 10 | 0.1819 | 0 | 17.61 | 0 | 0 | 100 | wf-artic report | NA: sample excluded | NA | NA: sample excluded | No |
| 28d_1541 | Late Dec 2022 | 33 | 0.4379 | 0 | 10.85 | 1.14 | 1.12 | 98.87 | wf-artic report | NA: sample excluded | NA | NA: sample excluded | No |
| 28d_1542 | Late Dec 2022 | 8 | 0.1375 | 0 | 13.47 | 0 | 0 | 100 | wf-artic report | NA: sample excluded | NA | NA: sample excluded | No |
| 28d_1543 | Late Dec 2022 | 2 | 0.0284 | 0 | 2.16 | 0 | 0 | 100 | wf-artic report | NA: sample excluded | NA | NA: sample excluded | No |
| 28d_1544 | Late Dec 2022 | 364 | 6.2369 | 0 | 10.77 | 3.67 | 3.67 | 96.33 | Nextclade input | bad: missingData bad | GA.7.1 | Unquantified; provisional | Yes |
| 28d_1545 | Late Dec 2022 | 2 | 0.0321 | 0 | 2.66 | 0 | 0 | 100 | wf-artic report | NA: sample excluded | NA | NA: sample excluded | No |
| 28d_1546 | Late Dec 2022 | NA | NA | NA | NA | NA | NA | 100 | wf-artic report | NA: sample excluded | NA | NA: sample excluded | No |
| 28d_1547 | Late Dec 2022 | 2 | 0.0495 | 0 | 3.53 | 0 | 0 | 100 | wf-artic report | NA: sample excluded | NA | NA: sample excluded | No |
| 28d_1548 | Late Dec 2022 | 3 | 0.0506 | 0 | 5.06 | 0 | 0 | 100 | wf-artic report | NA: sample excluded | NA | NA: sample excluded | No |
| 28d_1549 | Late Dec 2022 | NA | NA | NA | NA | NA | NA | 100 | wf-artic report | NA: sample excluded | NA | NA: sample excluded | No |
| 28d_1550 | Late Dec 2022 | 5 | 0.1316 | 0 | 13.16 | 0 | 0 | 100 | wf-artic report | NA: sample excluded | NA | NA: sample excluded | No |
| 28d_1551 | Late Dec 2022 | 5 | 0.1288 | 0 | 12.88 | 0 | 0 | 100 | wf-artic report | NA: sample excluded | NA | NA: sample excluded | No |
| 28d_1552 | Late Dec 2022 | NA | NA | NA | NA | NA | NA | 100 | wf-artic report | NA: sample excluded | NA | NA: sample excluded | No |
| 28d_1553 | Late Dec 2022 | 13 | 0.2462 | 0 | 19.8 | 0 | 0 | 100 | wf-artic report | NA: sample excluded | NA | NA: sample excluded | No |
| 9f_1634 | Early Feb 2023 | 218 | 4.3284 | 0 | 17.21 | 3.64 | 3.64 | 96.36 | Nextclade input | bad: missingData bad | BA.1.1 | Unquantified; provisional | Yes |
| 9f_1635 | Early Feb 2023 | 256 | 4.7652 | 0 | 4.15 | 3.46 | 3.46 | 96.54 | wf-artic report | NA: sample excluded | NA | NA: sample excluded | No |
| 9f_1636 | Early Feb 2023 | 46 | 0.6763 | 0 | 6.59 | 3.89 | 0 | 100 | wf-artic report | NA: sample excluded | NA | NA: sample excluded | No |
| 9f_1637 | Early Feb 2023 | 5 | 0.0847 | 0 | 8.47 | 0 | 0 | 100 | wf-artic report | NA: sample excluded | NA | NA: sample excluded | No |
| 9f_1638 | Early Feb 2023 | 105 | 1.5558 | 0 | 10.34 | 5.3 | 3.69 | 96.27 | Nextclade input | bad: missingData bad | AY.4 | Unquantified; provisional | Yes |
| 9f_1639 | Early Feb 2023 | 373 | 6.8363 | 0 | 14.12 | 7.05 | 7.05 | 92.95 | Nextclade input | bad: missingData bad | XBB.1.5 | Unquantified; provisional | Yes |
| 9f_1640 | Early Feb 2023 | 10 | 0.1657 | 0 | 14.42 | 0 | 0 | 100 | wf-artic report | NA: sample excluded | NA | NA: sample excluded | No |
| 9f_1641 | Early Feb 2023 | 304 | 6.6112 | 0 | 17.81 | 3.76 | 3.76 | 96.25 | Nextclade input | bad: missingData bad | BA.2 | Unquantified; provisional | Yes |
| 9f_1642 | Early Feb 2023 | 62 | 0.8939 | 0 | 18.51 | 4.66 | 0.92 | 98.89 | Nextclade input | bad: missingData bad | AY.4 | Unquantified; provisional | Yes |
| 9f_1643 | Early Feb 2023 | 12 | 0.2086 | 0 | 20.43 | 0 | 0 | 100 | wf-artic report | NA: sample excluded | NA | NA: sample excluded | No |
| 9f_1644 | Early Feb 2023 | 3 | 0.0457 | 0 | 3.78 | 0 | 0 | 100 | wf-artic report | NA: sample excluded | NA | NA: sample excluded | No |
| 9f_1645 | Early Feb 2023 | 148 | 2.8361 | 0 | 14.21 | 3.73 | 3.73 | 96.27 | Nextclade input | bad: missingData bad | BA.2.3.20 | Unquantified; provisional | Yes |
| 28f_1646 | Late Feb 2023 | 2 | 0.0513 | 0 | 5.13 | 0 | 0 | 100 | wf-artic report | NA: sample excluded | NA | NA: sample excluded | No |
| 28f_1647 | Late Feb 2023 | 1 | 0.0232 | 0 | 2.32 | 0 | 0 | 100 | wf-artic report | NA: sample excluded | NA | NA: sample excluded | No |
| 28f_1648 | Late Feb 2023 | 4 | 0.1094 | 0 | 10.94 | 0 | 0 | 100 | wf-artic report | NA: sample excluded | NA | NA: sample excluded | No |
| 28f_1649 | Late Feb 2023 | 3 | 0.0498 | 0 | 4.98 | 0 | 0 | 100 | wf-artic report | NA: sample excluded | NA | NA: sample excluded | No |
| 28f_1650 | Late Feb 2023 | 1 | 0.0266 | 0 | 2.66 | 0 | 0 | 100 | wf-artic report | NA: sample excluded | NA | NA: sample excluded | No |
| 28f_1651 | Late Feb 2023 | 2 | 0.0284 | 0 | 2.84 | 0 | 0 | 100 | wf-artic report | NA: sample excluded | NA | NA: sample excluded | No |
| 28f_1652 | Late Feb 2023 | 4 | 0.0632 | 0 | 6.32 | 0 | 0 | 100 | wf-artic report | NA: sample excluded | NA | NA: sample excluded | No |
| 28f_1653 | Late Feb 2023 | 5 | 0.0835 | 0 | 8.35 | 0 | 0 | 100 | wf-artic report | NA: sample excluded | NA | NA: sample excluded | No |
| 28f_1654 | Late Feb 2023 | 6 | 0.1097 | 0 | 10.85 | 0 | 0 | 100 | wf-artic report | NA: sample excluded | NA | NA: sample excluded | No |
| 28f_1655 | Late Feb 2023 | 6 | 0.1456 | 0 | 11.4 | 0 | 0 | 100 | wf-artic report | NA: sample excluded | NA | NA: sample excluded | No |
| 28f_1656 | Late Feb 2023 | 82 | 1.4972 | 0 | 9.97 | 3.64 | 3.47 | 96.52 | Nextclade input | bad: missingData bad | BQ.1.1 | Unquantified; provisional | Yes |
| 28f_1657 | Late Feb 2023 | 1 | 0.0174 | 0 | 1.74 | 0 | 0 | 100 | wf-artic report | NA: sample excluded | NA | NA: sample excluded | No |
| 28f_1658 | Late Feb 2023 | 2 | 0.0199 | 0 | 1.99 | 0 | 0 | 100 | wf-artic report | NA: sample excluded | NA | NA: sample excluded | No |
| 28f_1659 | Late Feb 2023 | 5 | 0.1003 | 0 | 9.86 | 0 | 0 | 100 | wf-artic report | NA: sample excluded | NA | NA: sample excluded | No |
| 28f_1660 | Late Feb 2023 | 4 | 0.0796 | 0 | 7.96 | 0 | 0 | 100 | wf-artic report | NA: sample excluded | NA | NA: sample excluded | No |
| 28f_1661 | Late Feb 2023 | 11 | 0.1915 | 0 | 16.5 | 0 | 0 | 100 | wf-artic report | NA: sample excluded | NA | NA: sample excluded | No |
| 28f_1662 | Late Feb 2023 | 5 | 0.11 | 0 | 10.83 | 0 | 0 | 100 | wf-artic report | NA: sample excluded | NA | NA: sample excluded | No |
| 28f_1663 | Late Feb 2023 | 2 | 0.053 | 0 | 5.3 | 0 | 0 | 100 | wf-artic report | NA: sample excluded | NA | NA: sample excluded | No |
| 28f_1664 | Late Feb 2023 | 3 | 0.0514 | 0 | 5.14 | 0 | 0 | 100 | wf-artic report | NA: sample excluded | NA | NA: sample excluded | No |
| 29ma_1844 | March 2023 | 13 | 0.2926 | 0 | 14.85 | 0 | 0 | 100 | wf-artic report | NA: sample excluded | NA | NA: sample excluded | No |
| 29ma_1845 | March 2023 | 8 | 0.1783 | 0 | 13.21 | 0 | 0 | 100 | wf-artic report | NA: sample excluded | NA | NA: sample excluded | No |
| 29ma_1846 | March 2023 | 14 | 0.1978 | 0 | 14.25 | 0 | 0 | 100 | wf-artic report | NA: sample excluded | NA | NA: sample excluded | No |
| 29ma_1847 | March 2023 | 13 | 0.2354 | 0 | 12.23 | 0 | 0 | 100 | wf-artic report | NA: sample excluded | NA | NA: sample excluded | No |
| 29ma_1848 | March 2023 | 1 | 0.0203 | 0 | 2.03 | 0 | 0 | 100 | wf-artic report | NA: sample excluded | NA | NA: sample excluded | No |
| 29ma_1849 | March 2023 | 4 | 0.0491 | 0 | 4.91 | 0 | 0 | 100 | wf-artic report | NA: sample excluded | NA | NA: sample excluded | No |
| 16m_1960 | May 2023 | 0 | 0 | 0 | 0 | 0 | 0 | 100 | wf-artic report | NA: sample excluded | NA | NA: sample excluded | No |
| 16m_1961 | May 2023 | 1 | 0.0318 | 0 | 3.18 | 0 | 0 | 100 | wf-artic report | NA: sample excluded | NA | NA: sample excluded | No |
| 16m_1962 | May 2023 | 0 | 0 | 0 | 0 | 0 | 0 | 100 | wf-artic report | NA: sample excluded | NA | NA: sample excluded | No |
| 16m_1963 | May 2023 | 2 | 0.0415 | 0 | 4.15 | 0 | 0 | 100 | wf-artic report | NA: sample excluded | NA | NA: sample excluded | No |
| 16m_1964 | May 2023 | 0 | 0 | 0 | 0 | 0 | 0 | 100 | wf-artic report | NA: sample excluded | NA | NA: sample excluded | No |
| 16m_1965 | May 2023 | 0 | 0 | 0 | 0 | 0 | 0 | 100 | wf-artic report | NA: sample excluded | NA | NA: sample excluded | No |
| 16m_1966 | May 2023 | 0 | 0 | 0 | 0 | 0 | 0 | 100 | wf-artic report | NA: sample excluded | NA | NA: sample excluded | No |
| 16m_1967 | May 2023 | 3 | 0.0498 | 0 | 4.98 | 0 | 0 | 100 | wf-artic report | NA: sample excluded | NA | NA: sample excluded | No |
| 16m_1968 | May 2023 | 0 | 0 | 0 | 0 | 0 | 0 | 100 | wf-artic report | NA: sample excluded | NA | NA: sample excluded | No |
| 16m_1969 | May 2023 | 1 | 0.031 | 0 | 3.1 | 0 | 0 | 100 | wf-artic report | NA: sample excluded | NA | NA: sample excluded | No |
| 16m_1970 | May 2023 | 707 | 18.3402 | 0 | 8.56 | 7.17 | 7.17 | 92.83 | Nextclade input | bad: missingData bad | BA.2.12.1 | Unquantified; provisional | Yes |
| 16m_1971 | May 2023 | 400 | 12.7861 | 0 | 3.46 | 3.46 | 3.46 | 96.54 | Nextclade input | bad: missingData bad | GJ.1.2 | Unquantified; provisional | Yes |
| 16m_1972 | May 2023 | 2 | 0.0419 | 0 | 4.19 | 0 | 0 | 100 | wf-artic report | NA: sample excluded | NA | NA: sample excluded | No |
| 16m_1973 | May 2023 | 0 | 0 | 0 | 0 | 0 | 0 | 100 | wf-artic report | NA: sample excluded | NA | NA: sample excluded | No |
| 16m_1974 | May 2023 | 1 | 0.0339 | 0 | 3.39 | 0 | 0 | 100 | wf-artic report | NA: sample excluded | NA | NA: sample excluded | No |
| 16m_1975 | May 2023 | 328 | 9.0473 | 0 | 3.46 | 3.46 | 3.46 | 96.54 | Nextclade input | bad: missingData bad | XBB.1.16 | Unquantified; provisional | Yes |
| 16m_1976 | May 2023 | 912 | 28.2224 | 0 | 10.99 | 10.99 | 10.99 | 89.01 | Nextclade input | bad: missingData bad | XBB.1.16 | Unquantified; provisional | Yes |
| 16m_1977 | May 2023 | 0 | 0 | 0 | 0 | 0 | 0 | 100 | wf-artic report | NA: sample excluded | NA | NA: sample excluded | No |
| 16m_1978 | May 2023 | 1 | 0.0302 | 0 | 3.02 | 0 | 0 | 100 | wf-artic report | NA: sample excluded | NA | NA: sample excluded | No |
| 16m_1979 | May 2023 | 0 | 0 | 0 | 0 | 0 | 0 | 100 | wf-artic report | NA: sample excluded | NA | NA: sample excluded | No |
| 16m_1980 | May 2023 | 1273 | 37.9809 | 0 | 13.49 | 13.48 | 13.48 | 86.55 | Nextclade input | bad: missingData bad | XBB.1.16 | Unquantified; provisional | Yes |
| 16m_1981 | May 2023 | 2 | 0.0499 | 0 | 4.99 | 0 | 0 | 100 | wf-artic report | NA: sample excluded | NA | NA: sample excluded | No |
| 16m_1982 | May 2023 | 0 | 0 | 0 | 0 | 0 | 0 | 100 | wf-artic report | NA: sample excluded | NA | NA: sample excluded | No |
| 6j_2144 | June 2023 | 3002 | 65.9527 | 0 | 33.48 | 33.14 | 31.29 | 68.6 | Nextclade input | bad: missingData bad | BA.2 | Unquantified; provisional | Yes |
| 6j_2145 | June 2023 | 2534 | 49.35 | 0 | 35.98 | 32.58 | 25.94 | 74.02 | Nextclade input | bad: missingData bad | BN.1.4.3 | Unquantified; provisional | Yes |
| 6j_2146 | June 2023 | 2033 | 30.8691 | 0 | 27.03 | 22.25 | 18.38 | 81.38 | Nextclade input | bad: missingData bad | CK.1.1.1 | Unquantified; provisional | Yes |
| 6j_2147 | June 2023 | 2895 | 67.4556 | 0 | 29.44 | 24.86 | 23.55 | 76.46 | Nextclade input | bad: missingData bad | BF.32 | Unquantified; provisional | Yes |
| 6j_2148 | June 2023 | 2738 | 58.2459 | 0 | 39.49 | 37.81 | 32.06 | 67.86 | Nextclade input | bad: missingData bad | XDB | Unquantified; provisional | Yes |
| 6j_2149 | June 2023 | 1815 | 25.5906 | 0 | 31.35 | 22.48 | 19.88 | 79.66 | Nextclade input | bad: missingData bad | BA.2 | Unquantified; provisional | Yes |
| 6j_2150 | June 2023 | 1690 | 29.0981 | 0 | 35.65 | 23.55 | 18.9 | 81.11 | Nextclade input | bad: missingData bad | XBB.1.16 | Unquantified; provisional | Yes |
| 6j_2151 | June 2023 | 2465 | 49.971 | 0 | 31.24 | 27 | 25.93 | 74 | Nextclade input | bad: missingData bad | BA.2 | Unquantified; provisional | Yes |
| 6j_2152 | June 2023 | 474 | 4.1541 | 0 | 14.43 | 3.87 | 3.39 | 96.58 | Nextclade input | bad: missingData bad | XBB.1.16 | Unquantified; provisional | Yes |

Sample-level alignment coverage and QC metrics and consensus quality for 108 samples (4 of the 8 samples of the batch 13 December 2022 BAM records not retrievable) including the 28 samples retained post-exclusion criteria for the phylogenetic placements. Primary mapped-read counts and whole-reference mean/median depth and breadth at $\geq$ 1x,$\geq$ 10x and $\geq$ 20x were obtained from primer-trimmed, sorted BAMs (Binary Alignment Maps). Depth calculations include zero-depth positions across the reference sequence MN908947.3 (29,903 bases). N percentages and Nextclade QC for retained samples were obtained from the Nextclade web v3.14.1 JSON export along with the provisional Pango labels. Retained-sample N percentages equal 100 times the N count divided by input sequence length, excluding alignment gaps. For other samples, N percentages are report-derived from wf-artic (100 times ncount/seqlen) where available. All 28 retained sequences had bad overall Nextclade QC because of low coverage. Tree inclusion records the reported analysis and does not indicate that reliability criteria were met. 'NA' denotes unavailable information and, 'NA: sample excluded denotes' exclusion from the Nextclade web analysis due to exclusion criteria mentioned earlier in Methodology.

***Supplementary Table S7. Freyja deconvolution results for May and June 2023 batches***

| **Batch** | **Sample ID** | **Freyja summarized group** | **Demix abundance (%)** | **Bootstrap median (%)** | **Bootstrap 2.5th percentile (%)** | **Bootstrap 97.5th percentile (%)** | **Genome breadth ≥10× (%)** | **Demix residual** | **Bootstrap data** |
| --- | --- | --- | --- | --- | --- | --- | --- | --- | --- |
| May 2023 | 16m_1970 | XBB* (XBB.X) | 21.12 | 20.16 | 4.83 | 24.95 | 7.17 | 0.452 | Bootstrap completed |
|  |  | XBB.1.5* [Omicron (XBB.1.5.X)] | 20.59 | 19.93 | 4.09 | 22.86 | 7.17 | 0.452 | Bootstrap completed |
|  |  | XBB.1.9.1* [Omicron (XBB.1.9.1.X)] | 11.46 | 11.29 | 2.3 | 13.27 | 7.17 | 0.452 | Bootstrap completed |
|  |  | BA.2.75* [Omicron (BA.2.75.X)] | 10.58 | 10.66 | 0 | 11.44 | 7.17 | 0.452 | Bootstrap completed |
|  |  | CH.1.1* [Omicron (CH.1.1.X)] | 7.12 | 6.57 | 0.98 | 9.8 | 7.17 | 0.452 | Bootstrap completed |
|  |  | Omicron | 7 | 6.81 | 3.42 | 9.79 | 7.17 | 0.452 | Bootstrap completed |
|  |  | XBB.2.3* (XBB.2.3.X) | 6.41 | 6.45 | 0 | 7.04 | 7.17 | 0.452 | Bootstrap completed |
|  |  | EG.5* [Omicron (EG.5.X)] | 4.49 | 4.53 | 0 | 4.95 | 7.17 | 0.452 | Bootstrap completed |
|  |  | XBB.1.16* [Omicron (XBB.1.16.X)] | 4.06 | 4.01 | 0 | 4.37 | 7.17 | 0.452 | Bootstrap completed |
|  |  | XBB.1.9.2* [Omicron (XBB.1.9.2.X)] | 4.02 | 3.82 | 0 | 4.9 | 7.17 | 0.452 | Bootstrap completed |
|  |  | Other | 3.15 | 2.57 | 0 | 4.48 | 7.17 | 0.452 | Bootstrap completed |
|  | 16m_1971 | XBB.2.3* (XBB.2.3.X) | 95.48 | NA | NA | NA | 3.46 | 1.029 | Bootstrap failed |
|  |  | Omicron | 1.25 | NA | NA | NA | 3.46 | 1.029 | Bootstrap failed |
|  |  | Other | 1.14 | NA | NA | NA | 3.46 | 1.029 | Bootstrap failed |
|  |  | BA.2.75* [Omicron (BA.2.75.X)] | 0.38 | NA | NA | NA | 3.46 | 1.029 | Bootstrap failed |
|  |  | XBB* (XBB.X) | 0.37 | NA | NA | NA | 3.46 | 1.029 | Bootstrap failed |
|  |  | XBB.1.9.2* [Omicron (XBB.1.9.2.X)] | 0.35 | NA | NA | NA | 3.46 | 1.029 | Bootstrap failed |
|  |  | XBB.1.9.1* [Omicron (XBB.1.9.1.X)] | 0.1 | NA | NA | NA | 3.46 | 1.029 | Bootstrap failed |
|  |  | XBB.1.5* [Omicron (XBB.1.5.X)] | 0.1 | NA | NA | NA | 3.46 | 1.029 | Bootstrap failed |
|  | 16m_1976 | XBB.1.16* [Omicron (XBB.1.16.X)] | 85.2 | NA | NA | NA | 10.99 | 0.609 | Bootstrap failed |
|  |  | BA.2.75* [Omicron (BA.2.75.X)] | 10.72 | NA | NA | NA | 10.99 | 0.609 | Bootstrap failed |
|  |  | Other | 2.08 | NA | NA | NA | 10.99 | 0.609 | Bootstrap failed |
|  |  | CH.1.1* [Omicron (CH.1.1.X)] | 2 | NA | NA | NA | 10.99 | 0.609 | Bootstrap failed |
|  | 16m_1980 | XBB.1.16* [Omicron (XBB.1.16.X)] | 83.87 | 84.04 | 80.6 | 87.61 | 13.46 | 0.495 | Bootstrap completed |
|  |  | XBB* (XBB.X) | 3.23 | 3.81 | 0 | 10.27 | 13.46 | 0.495 | Bootstrap completed |
|  |  | Other | 2.12 | 2.09 | 1.77 | 2.58 | 13.46 | 0.495 | Bootstrap completed |
|  |  | XBB.1.9.1* [Omicron (XBB.1.9.1.X)] | 0.87 | 0.92 | 0 | 10.42 | 13.46 | 0.495 | Bootstrap completed |
| June 2023 | 6j_2144 | Omicron | 100 | 100 | 99.99 | 100 | 31.89 | 6.33 | Bootstrap completed |
|  | 6j_2145 | XBB.1.16* [Omicron (XBB.1.16.X)] | 64.07 | 64.16 | 4.32 | 68.75 | 28.98 | 4.477 | Bootstrap completed |
|  |  | Omicron | 31.17 | 27.69 | 2.65 | 94.49 | 28.98 | 4.477 | Bootstrap completed |
|  |  | BA.2.75* [Omicron (BA.2.75.X)] | 2.49 | 2.34 | 0 | 6.67 | 28.98 | 4.477 | Bootstrap completed |
|  |  | XBB* (XBB.X) | 1.79 | 1.84 | 0 | 5.78 | 28.98 | 4.477 | Bootstrap completed |
|  | 6j_2146 | Omicron | 99.46 | 100 | 99.05 | 100 | 19.47 | 2.948 | Bootstrap completed |
|  |  | Other | 0.49 | 0 | 0 | 0.55 | 19.47 | 2.948 | Bootstrap completed |
|  | 6j_2147 | Omicron | 91.55 | 91.6 | 86.65 | 99.99 | 23.61 | 4.085 | Bootstrap completed |
|  |  | BA.2.75* [Omicron (BA.2.75.X)] | 8.45 | 8.39 | 0 | 13.33 | 23.61 | 4.085 | Bootstrap completed |
|  | 6j_2148 | Other | 99.23 | 99.29 | 98.19 | 100 | 34.93 | 4.172 | Bootstrap completed |
|  |  | XBB* (XBB.X) | 0.76 | 0.7 | 0 | 1.78 | 34.93 | 4.172 | Bootstrap completed |
|  | 6j_2149 | Omicron | 99.99 | 100 | 99.99 | 100 | 20.53 | 1.857 | Bootstrap completed |
|  | 6j_2150 | XBB.1.16* [Omicron (XBB.1.16.X)] | 72.16 | NA | NA | NA | 20.48 | 2.392 | Bootstrap failed |
|  |  | Other | 14.16 | NA | NA | NA | 20.48 | 2.392 | Bootstrap failed |
|  |  | Omicron | 10.96 | NA | NA | NA | 20.48 | 2.392 | Bootstrap failed |
|  |  | XBB* (XBB.X) | 1.67 | NA | NA | NA | 20.48 | 2.392 | Bootstrap failed |
|  |  | BA.2.75* [Omicron (BA.2.75.X)] | 1.04 | NA | NA | NA | 20.48 | 2.392 | Bootstrap failed |
|  | 6j_2151 | Omicron | 56.52 | 56.12 | 45.98 | 68.08 | 26.54 | 2.877 | Bootstrap completed |
|  |  | BA.2.75* [Omicron (BA.2.75.X)] | 43.48 | 43.87 | 31.91 | 54.01 | 26.54 | 2.877 | Bootstrap completed |
|  | 6j_2152 | Other | 91.34 | NA | NA | NA | 3.52 | 0.385 | Bootstrap failed |
|  |  | EG.5* [Omicron (EG.5.X)] | 6.25 | NA | NA | NA | 3.52 | 0.385 | Bootstrap failed |
|  |  | BA.2.75* [Omicron (BA.2.75.X)] | 1.29 | NA | NA | NA | 3.52 | 0.385 | Bootstrap failed |
|  |  | Omicron | 0.65 | NA | NA | NA | 3.52 | 0.385 | Bootstrap failed |
|  |  | XBB* (XBB.X) | 0.44 | NA | NA | NA | 3.52 | 0.385 | Bootstrap failed |

Exploratory Freyja lineage deconvolution estimates for wastewater samples from May and June 2023. Summarized lineage-group abundances estimated by Freyja Demix, bootstrap medians and central 95% percentile intervals where available, genome breadth coverage at ≥10x, model-fitting residuals, and bootstrap status are tabulated above. Multiple lineage-group estimates may be reported for a single sample. The abundance percentages represent model-derived relative estimates rather than direct proportions of sequencing reads or community-level lineage prevalence. Bootstrap failures and unavailable results are represented by ‘NA’. The results should be interpreted in the context of limited genome breadth and the provisional consensus assignments described in supplementary tables S5 and S6 above.
